# Temporal clustering of respiratory events is associated with major adverse cardiovascular events and cardiovascular mortality in patients with obstructive sleep apnea

**DOI:** 10.64898/2026.11.24.26368729

**Authors:** Serajeddin Ebrahimian, Mathias Baumert, Timothy Howarth, Tuomas Karhu, Masoumeh Tashakori, Saara Sillanmäki, Juha Töyräs, Antti Kulkas, Ludger Grote, Martino Pengo, Carolina Lombardi, Raquel Bailon, Sobhan Salari Shahrbabaki, Philip de Chazal, Frida Sandberg, Johan Verbraecken, Walter T. McNicholas, Virend K. Somers, Philip Terrill, Timo Leppanen, Samu Kainulainen

**Author notes:** Corresponding author: Serajeddin Ebrahimian, Ph.D. Department of Technical Physics, University of Eastern Finland P.O. Box 1627 (Canthia), 70211 Kuopio.

## Abstract

**Background:** Respiratory events in obstructive sleep apnea (OSA) are unevenly distributed throughout sleep and associated with immediate and distinct cardiac responses. We hypothesized that temporally clustered respiratory events increase event-related cardiac responses and that patients with a higher number of clustered events have an increased risk of cardiovascular (CV) complications.

**Methods:** We analyzed polysomnographic recordings from three cohorts: Antwerp (n=854), Osteoporotic Fractures in Men (n=2,464), and Sleep Heart Health Study (SHHS; n=5,521). Respiratory event clusters (RECs) were defined using different inter-event interval thresholds (RECx denotes the x-second threshold); events separated by longer intervals were classified as isolated. Mixed-effects models were utilized to compare cardiac responses (maximum RR_within-event_ − minimum RR_post-event_, ΔRR) between clustered and isolated events. Associations of REC normalized by sleep time (NREC) with major adverse cardiovascular events (MACE) and CV mortality were assessed using adjusted Cox regressions.

**Results:** ΔRRs were significantly increased in RECs compared to isolated events across all three datasets. Among the evaluated clustering thresholds, NREC40 showed the most consistent association with MACE and CV mortality after multivariable adjustment in SHHS. Participants in the NREC40 quartiles Q2-Q4 had a higher risk of MACE (Hazard ratio [HR]:1.31, 95% CI:1.13–1.53) and CV mortality (HR:1.62, 95% CI:1.17– 2.25) than those in Q1.

**Conclusions:** Cardiac responses to respiratory events are significantly increased in RECs and clustered events are associated with MACE and CV mortality. These findings suggest that the temporal organization of respiratory events represents a clinically relevant dimension of OSA severity that is not captured by conventional measures.

## Introduction

Obstructive sleep apnea (OSA) is a highly prevalent sleep disorder associated with adverse long-term health consequences such as cardiovascular (CV) morbidity and mortality [1–3]. OSA is characterized by repeated respiratory events including complete (apnea) or partial (hypopnea) airway obstructions during sleep. These respiratory events are known to trigger distinct and varying physiological responses [4–6]. Specifically, respiratory events are associated with immediate cardiac responses including prolongation of RR-intervals during events and RR-interval shortening after events [4, 6]. Even though the diagnosis and severity estimation of OSA is based on the average number of respiratory events per hour of sleep (i.e. the apnea-hypopnea index; AHI), OSA-related respiratory events are not uniformly distributed throughout the night. Sleep in OSA patients can involve periods without any breathing obstructions while other periods can involve temporally clustered events in close succession. As respiratory events lead to distinct cardiac responses, occurrences of events in close succession can lead to sustained cardiac alterations and potentially cause amplified responses and increased CV stress. While the impact of event proximity on CV function has not been fully explored, elevated brain activity and post-event heart rate surges have been observed within events in proximity [7–9]. However, the temporal formation of respiratory events is not generally evaluated as part of CV risk assessment in OSA patients.

Although AHI is the traditional OSA metric, it has been shown to be a suboptimal predictor of OSA-related CV consequences [2], and alternative metrics incorporating different aspects of OSA burden such as sleep fragmentation [10], ventilatory disturbance [11], nocturnal respiratory rate [12], hypoxemic load [13–15], and event-specific CV responses [16, 17], may provide better predictions. However, characteristics of the temporal occurrence of respiratory events are not considered as part of OSA-related CV risk stratification, yet regularity of event occurrence has been shown to predict CV disease and all-cause mortality [18]. Thus, the temporal organization of respiratory events may represent a distinct phenotypic dimension of OSA that is not captured by event frequency measures such as the AHI alone.

Whether and to what degree event clusters contribute to CV responses and CV risk, and the mechanics enabling potential utilization of metrics representing clustered events are yet to be understood. To the best of our knowledge, there have been no studies to address potential association between respiratory events clustering and CV risk. We hypothesized that temporally clustered respiratory events lead to elevated CV responses and that patients with higher occurrences of events in clusters are at higher risk of adverse CV outcomes. Thus, we aimed to investigate whether occurrences of respiratory events in clusters impose higher stress on CV function and whether metrics representing respiratory events clusters can predict CV events and mortality in OSA patients.

## Methods

### Study populations

This study involved three independent retrospective cohorts with available polysomnography (PSG) recordings. The Antwerp cohort consisted of 1245 PSG recordings gathered from suspected OSA patients as part of standard clinical care between 2006-2013 in Antwerp, Belgium, using the Schwarzer PSG system (Natus Europe GmbH, Planegg, Germany). Information regarding medical diagnosis and history of medication was collected from medical records. The Osteoporotic Fractures in Men (MrOS) sleep study recruited 3135 participants between 2003-2005 [19], with 2907 having PSG recordings available at the National Sleep Research Resources (NSRR) [20]. The Sleep Heart Health Study (SHHS) recruited 6841 participants between 1995-1998 [21], with 5793 available PSG recordings. Furthermore, the SHHS dataset included follow-up measurements (mean follow-up 10.7±3.1 years) with mortality and CV data available for 4900 participants. Further details regarding recruitment, follow-ups, PSG measurements/scoring, and available medical history information for MrOS and SHHS datasets have been reported previously [22–24]. All datasets involved baseline information of participants, including demographics, comorbidities, and medication history, either through medical records or surveys. After further assessment, patients with low-quality or missing ECG recordings (27 in Antwerp, 23 in MrOS, and 47 in SHHS), less than 3 scored respiratory events (128 in Antwerp, 20 in MrOS, and 23 in SHSS), incomplete background information (36 in Antwerp, 47 in MrOS, and 87 in SHHS), and patients with significant arrhythmia or having a pacemaker (200 in Antwerp, 353 in MrOS, and 115 in SHHS) were excluded from further analysis. Thus, PSG recordings from 854 participants in the Antwerp cohort, 2464 in MrOS, and 5521 in SHHS were utilized in further analysis (Table 1), which totals the final number of baseline PSG recordings analyzed to 8839. For survival analysis in the SHHS dataset, patients with incomplete demographic information were excluded, leaving 4857 patients for survival analysis. All procedures performed in studies involving human participants were done in accordance with the ethical standards of the institutional and/or national research committee and the Declaration of Helsinki. A positive ethical statement was obtained from the Ethical Committee of Antwerp University Hospital (EC 7/33/184) regarding the Antwerp dataset. Permission to access the MrOS and SHHS datasets was obtained from the NSRR repository.

**Table 1.** Population characteristics of baseline PSG recordings in Antwerp, Osteoporotic Fractures in Men (MrOS), and Sleep Heart Health Study (SHHS) cohorts. Values are presented as counts (%) or median (interquartile range) where appropriate.

| **Characteristics** | **Antwerp (n=854)** | **MrOS (n=2464)** | **SHHS(n=5521)** |
|---|---|---|---|
| **Age (years)** | 50 (42-57) | 75 (72-80) | 63 (55-72) |
| **Male sex** | 688 (80.6%) | 2462 (100%) | 2614 (47.3%) |
| **BMI (kg/m2)** | 28.8 (26.0-32.3) | 27 (25.0-29.0) | 27.5 (24.7-30.8) |
| **Race** |  |  |  |
| **White** | 841 (98.5%) | 2221 (90.1%) | 4690 (85.0%) |
| **Black** | 7 (0.8%) | 88 (3.6%) | 465 (8.4%) |
| **Other** | 6 (0.7%) | 155 (6.3%) | 366 (6.6%) |
| **Ever smoker** | 242 (28.4%) | 1498 (60.8%) | 2929 (53.0%) |
| **AHI (1/h)** | 23.0 (11.6-40.3) | 14.0 (7.0-26.0) | 13.17 (6.7-23.7) |
| **TST (h)** | 6.4 (5.8-7.0) | 6.2 (5.3-6.7) | 6.1 (5.4-6.8) |
| **CVD\*** | 75 (8.8%) | 804 (32.6%) | 639 (11.6%) |
| **Stroke/TIA** | 9 (1.1%) | 250 (10.1%) | 172 (3.1%) |
| **Hypertension** | 253 (29.6%) | 1208 (49.0%) | 2309 (41.8%) |
| **COPD** | 36 (4.2%) | 128 (5.2%) | 54 (1.0%) |
| **Diabetes mellitus** | 60 (7.0%) | 327 (13.3%) | 476 (8.6%) |
| **Asthma** | 69 (8.1%) | 186 (7.5%) | 372 (6.7%) |
| **Beta blockers** | 115 (13.5%) | 600 (24.3%) | 704 (12.7%) |
| **Calcium channel blockers** | 74 (8.7%) | 353 (14.3%) | 766 (13.9%) |

BMI = body mass index, AHI = apnea-hypopnea index, TST = total sleep time, CVD = cardiovascular disease, TIA = transient ischemic attack, COPD = chronic obstructive pulmonary disease. **\***CVDs are different between datasets (ischemic heart disease, left ventricular hypertrophy, valvular heart disease, myocardial infarction [MI], cardiac failure, and coronary artery bypass graft surgery [CABG] in Antwerp; coronary heart disease, peripheral arterial disease, valvular heart disease, angina, congestive heart failure, MI, and CABG in MrOS; and angina, heart failure, MI, and CABG in SHHS)

### Definition of clustered events

Temporal clustering of respiratory events was defined based on the time interval between the end of the event and the onset of the following event (Figure 1). Respiratory events clusters (RECs) were defined separately for six time intervals with thresholds of 10, 20, 40, 60, 80, and 100 seconds, and events separated by longer intervals were considered as isolated events. Respiratory events were manually scored previously in each cohort according to the prevailing criteria at the time of data collection, and no rescoring was performed for the present analysis. To harmonize event definitions across cohorts, all scored apneas were included irrespective of type (obstructive, central, or mixed), whereas hypopneas were included only when they involved a ≥30% reduction in airflow accompanied by an oxygen desaturation and/or an arousal. Respiratory events were associated with desaturations if desaturations started within one minute after respiratory event onset and with arousal if arousal initiated up to 5 seconds after event termination based on manually scored desaturations and arousals. Based on the temporal nature of RECs definition, some events can be identified to belong to clustered events with different criteria.

**Figure 1.**
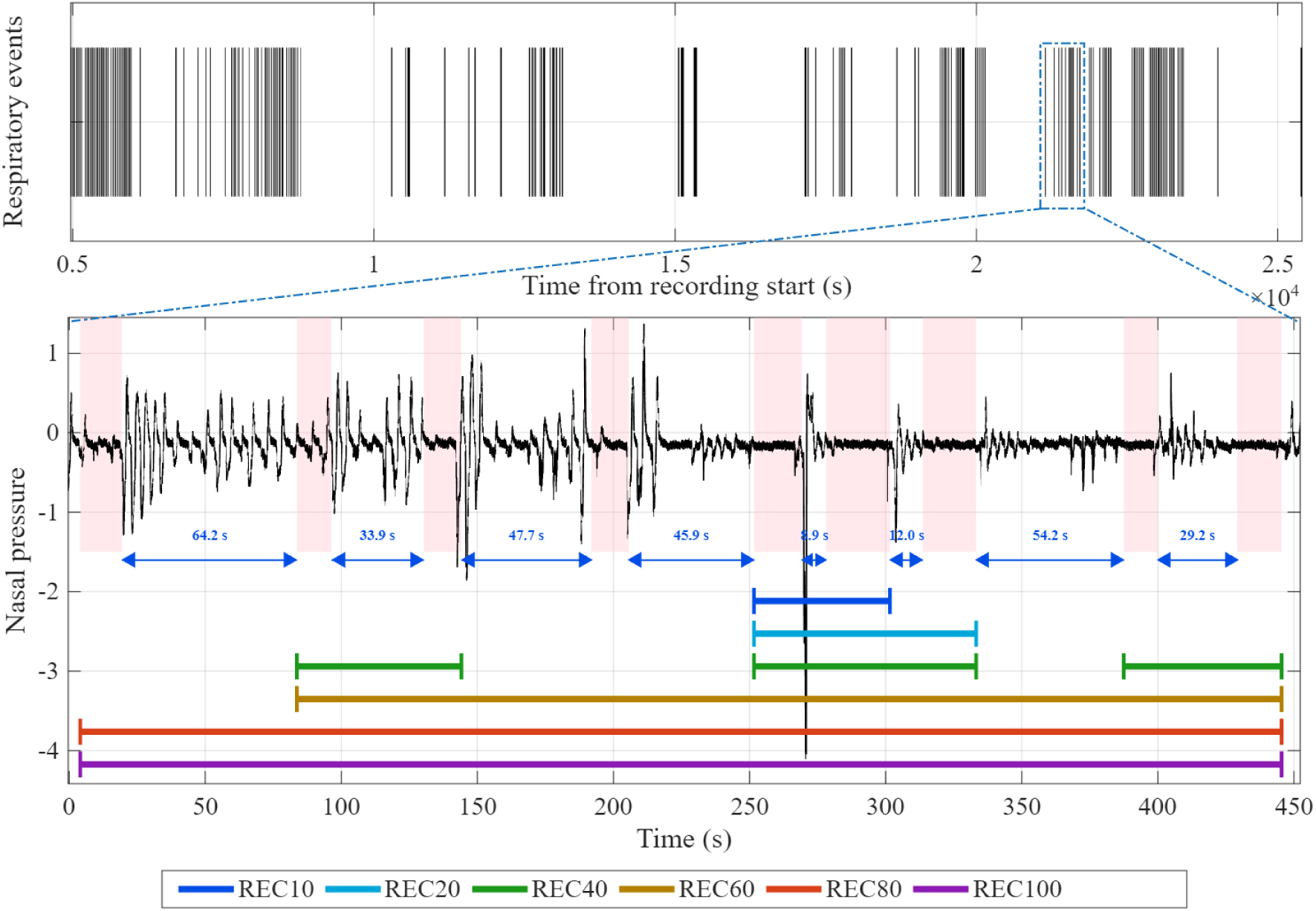
An example of respiratory events and the formation of clusters throughout the night. Different time intervals change how clustered events are defined. Pink shades represent scored respiratory events, and blue arrows represent the time between consecutive events. RECx =Respiratory events clusters defined by an x-second threshold.

We investigated whether ECG-measured cardiac electrical alterations differ between clustered and isolated events. All ECG signals were filtered with a fourth-order Butterworth band-pass filter (0.05– 40 Hz). ECGs with lower than 1000 Hz sampling frequency were upsampled to 1000 Hz before further processing. ECG signals were delineated with an automated ECG delineator [25]. To reduce the effects of noisy beats within recordings, an ensemble average ECG waveform from the whole night recording was generated and beats with less than 60% correlation with the average wave were considered noisy beats. Noisy beats and the RR-intervals formed with the preceding and following beats were excluded from the analysis.

Cardiac response to each respiratory event (ΔRR) was quantified as the difference between the maximum RR-interval during an event and the minimum RR-interval during a 10-second post-event segment. ECG segments related to within events and after events with more than 80% beat rejection or with heart rate < 30 bpm were excluded from analysis. Negative or physiologically improbable ΔRR values (>1500 ms) were excluded from further analysis.

To better characterize temporal RR-interval dynamics, respiratory events were also categorized into seven groups with <10, 10 to <20, 20 to<40, 40 to <60, 60 to <80, 80 to <100, and ≥100 seconds intervals to the subsequent event. For each respiratory event, RR-intervals were extracted from the event onset to 10 seconds post-event period. RR-series then normalized by the mean RRs in the 5 second period prior to the event onset. Normalized RR-series were interpolated to match sample sizes, after which the mean RR-interval series were calculated for each group.

### Statistical analysis

Two complementary analytical approaches were applied to investigate the effects of RECs (with RECx denoting RECs defined by an x-second threshold) on cardiac health: (1) their short-term impact on cardiac electrophysiological responses, and (2) their association with long-term CV outcomes.

#### Short-term effects of clustered events on cardiac responses

Linear mixed-effect models were utilized to assess how RECs, defined with different time thresholds, affect short-term cardiac responses compared to isolated events. These analyses were conducted separately in all three datasets (Antwerp, MrOS, and SHHS). For RECs, the mean ΔRR of all events within the cluster was considered for analysis. Log-transformed ΔRR was used as the dependent variable. All models were adjusted for multiple confounding factors, with individual patient identifiers considered as the random effects. Models were adjusted for age, sex, body mass index (BMI), number of events within clusters, and mean RR-interval in a 10-second window prior to isolated events or the beginning of clustered events as pre-cluster/pre-event baseline values. Models were further adjusted by broad categories of history of CV disease (including ischemic heart disease, left ventricular hypertrophy, valvular heart disease, myocardial infarction [MI], cardiac failure, and coronary artery bypass graft surgery [CABG] in Antwerp cohort; coronary artery disease, peripheral arterial disease, valvular heart disease, angina, congestive heart failure, MI, CABG in MrOS; and angina, heart failure, MI, and CABG in SHHS), cerebrovascular diseases (stroke or transient ischemic attack), comorbidities (including systemic hypertension, diabetes mellitus, asthma and chronic obstructive pulmonary disease [COPD]) and medications (including betablockers and calcium channel blockers). This categorization sought to control the effects of these conditions on cardiac responses without overwhelming the statistical model. Models’ residuals patterns were checked for problematic patterns. To ensure robustness of the models’ estimations, the bootstrapping approach with 1000 iterations was applied to adjust confidence intervals (CI) of model estimates.

#### Long-term cardiovascular effects of clustered events

We used unadjusted and adjusted Cox proportional hazards models to investigate the effect of clustered events on long-term major cardiovascular events (MACE) and CV mortality. The exposure variable in the Cox analysis was the number of RECs during the whole night normalized by total sleep time (NRECs). These analyses were conducted only in the SHHS dataset. Information on death in the SHHS dataset was identified and confirmed using written annual questionnaires, or telephone contacts with study participants or the next of kin, surveillance of local hospital records and community obituaries, and linkage with the Social Security Administration Death Master file [22]. CV-related mortality caused by death from MI, coronary artery disease, and stroke. MACE was defined as a compound variable including CV mortality, incidence of stroke, MI, congestive heart failure (CHF), angina, CABG, or revascularization.

Since the optimal temporal interval for defining clinically relevant REC has not been established, analyses across the different NRECs were considered exploratory. To facilitate clinical interpretability without a linearity assumption, NRECs were categorized into empirical quartiles.

Cumulative incidence survival analysis and log-rank testing were used for comparing unadjusted event incidence across quartiles for NRECs. Additionally, NRECs were further dichotomized using quartile-based cutoffs, separating patients with very few NRECs from others (Q1 vs. Q2-Q4). The covariates added to the adjusted Cox proportional hazards model were based on established factors affecting mortality. These covariates were age, sex, BMI, total sleep time (TST), race, smoking status, previous MI, previous stroke, previous CHF, COPD, diabetes mellitus, systemic hypertension, beta blockers, calcium channel blockers, angiotensin converting enzyme (ACE) inhibitors, and lipid lowering medications. Models fit was compared using the Akaike information criterion and likelihood ratio tests against a model with only covariate variables. Continuous variables were checked for linearity with the log-hazard outcome and modeled as categorical variables if a non-linear association was observed. The coefficient-specific and global proportional hazards assumption was assessed using Grambsch–Therneau tests [26].

The exposure (i.e. number of NRECs) was also examined as a continuous variable (linear and quadratic) and further tested using restricted cubic splines to explore the potential non-linear association of the continuous variables with the outcome. Further analyses evaluated the association of NRECs with CV mortality using a Fine-Gray model to consider non-CVD-related mortality as a competing risk for both MACE and CV-related mortality. Statistical analyses were conducted with MATLAB R2025b and RStudio with the limit for statistical significance set to *p*<0.05.

## Results

### Cardiac response and clustered events

Temporal patterns of RR-interval dynamics within and after events differed based on event distance from the next event (Figure 2). Events within less than 10 seconds and between 10 to 20 seconds distance with their subsequent events led to the highest within event RR-interval prolongations (Figure 2). Moreover, when events were closer than 10 seconds to their subsequent events, the post-event RR-interval shortening was relatively small compared to the pre-event. When event distances were between 20 to 40 seconds, the post-event RR-interval shortenings were greatest (Figure 2).

**Figure 2.**
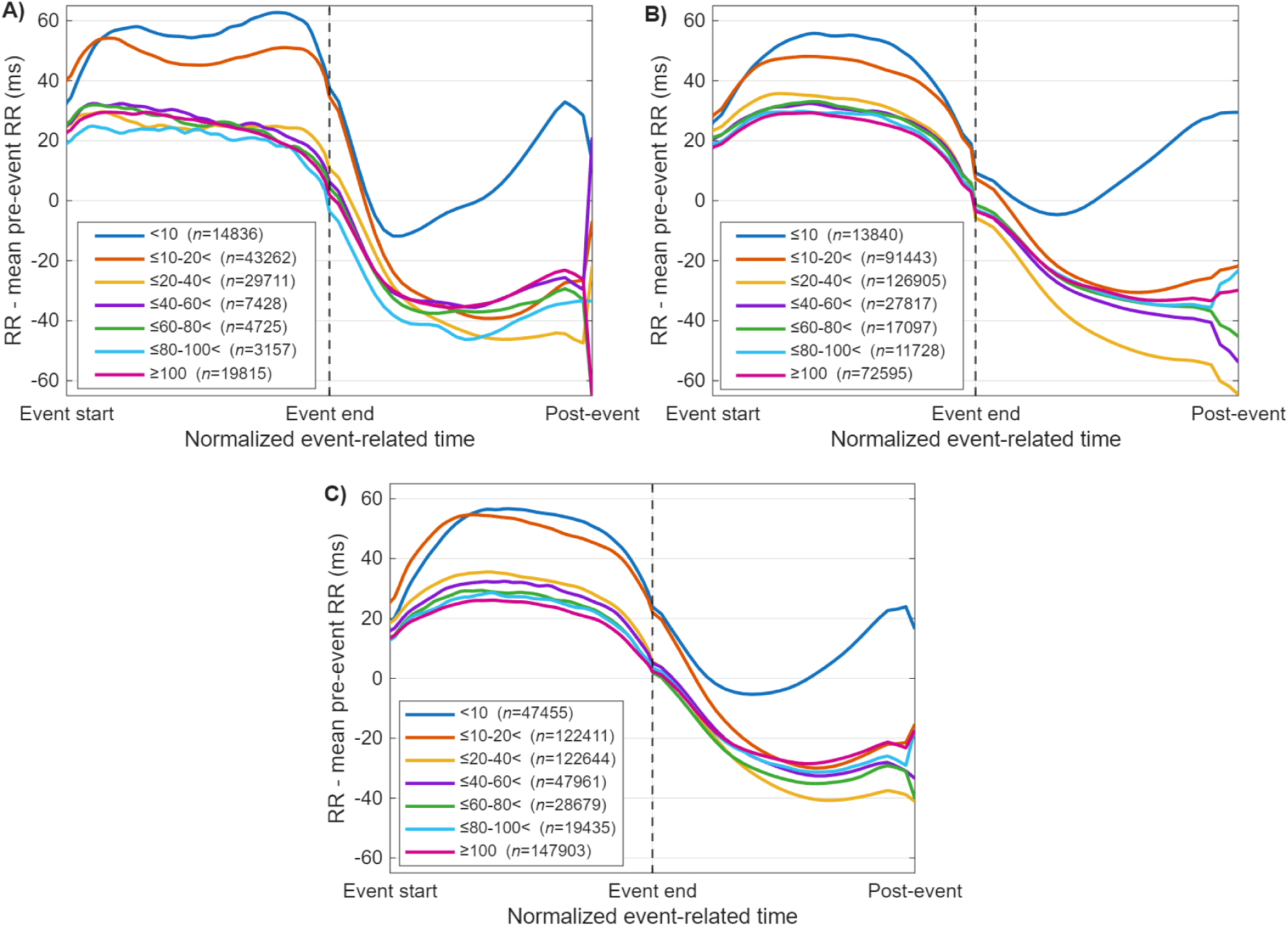
Aggregate event-related RR-interval series dynamics from event onset to 10 seconds post-event period stratified by the time intervals to the subsequent event in (A) Antwerp, (B) MrOS, and (C) SHHS datasets. For each event, RR-intervals were normalized by subtracting the mean pre-event RR, and events were grouped by the time to the subsequent respiratory event. RR series were interpolated to have the same sample size due to events having different durations. The final aggregate RR shapes were smoothed with a moving average filter.

Median (interquartile range) cardiac responses (i.e. ΔRR in milliseconds[ms]) in isolated events were 177 ms (111-276 ms) in the Antwerp dataset, 154 ms (82-321 ms) in the MrOS dataset, and 138 ms (80-236 ms) in SHHS dataset (Figure 3). However, ΔRRs increased in all REC categories compared to the isolated events across all three datasets (Figure 3). Peak median ΔRR of 232 ms and 175 ms were observed in REC20 in Antwerp and SHHS datasets, respectively, while in MrOS peak ΔRR of 198 ms was observed in REC40 (Figure 3).

**Figure 3.**
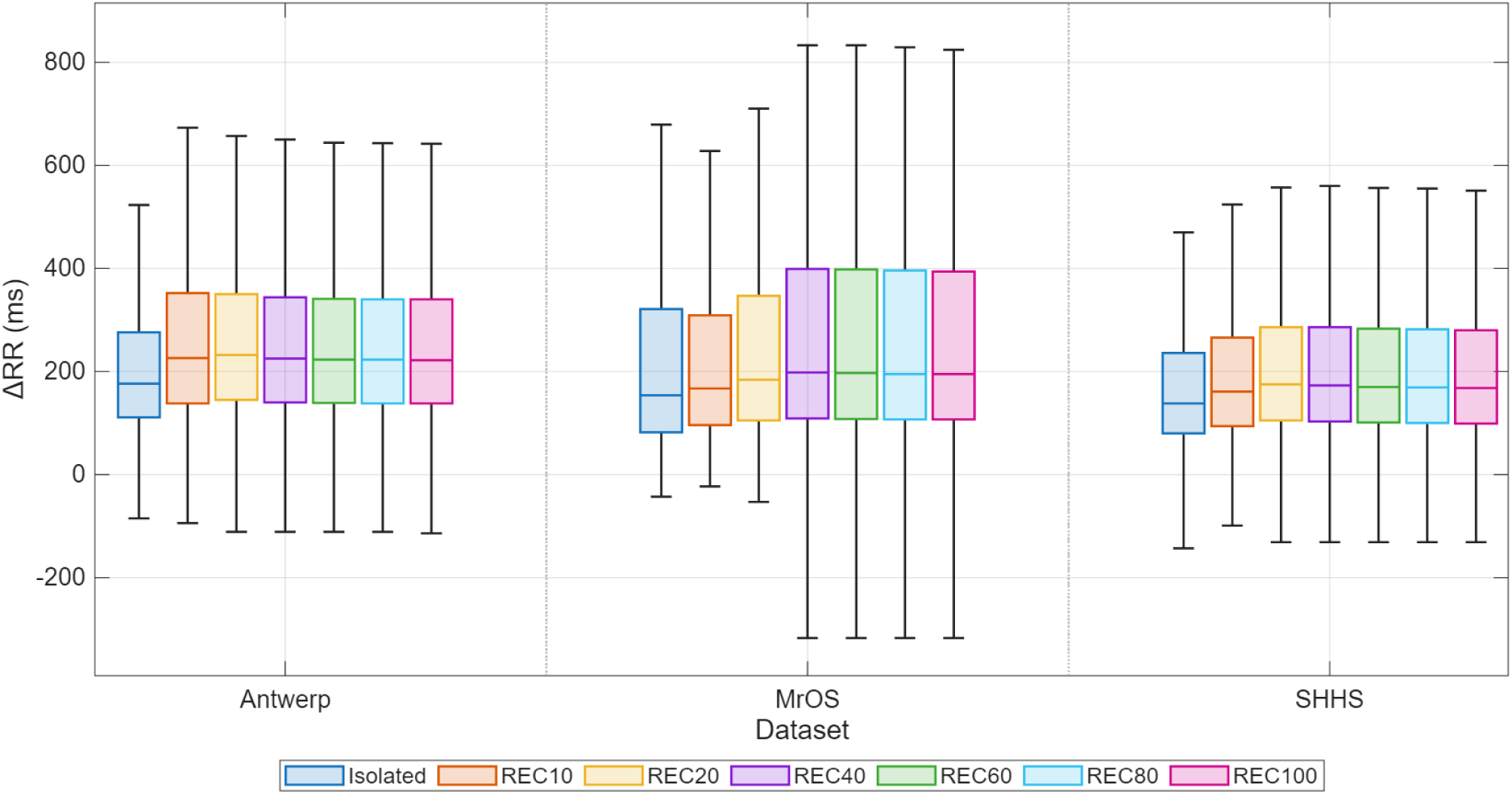
Boxplots of cardiac responses (ΔRR) to isolated and clustered events (RECs) across different datasets. RECx denotes respiratory events clusters defined by an x-second threshold.

The numbers of isolated events and RECs used in mixed effect modeling from each dataset after exclusion of noisy or improbable measurements are presented in Table 2. Mixed effect models showed increased ΔRRs (*p*<0.05) with all REC definitions compared to the isolated events across all datasets (Figure 4; Tables S1, S2, and S3 for complete variables; Figures S1, S2, and S3 for models’ residual analysis). Bootstrapped 95% CIs were used for inference due to the presence of heteroscedasticity in the models’ residuals. In the adjusted models RECs were associated with statistically significant increase in cardiac responses compared to isolated events. The REC10 resulted in the highest ΔRR increase of 21.3% (95%CI: 18.1-24.6%) in the Antwerp dataset, while REC20 resulted in the highest increases of 24.0% (22.4-25.7%) and 18.8% (17.7-19.9%) in MrOS and SHHS datasets, respectively (Figure 4). In addition, the higher number of events within clusters led to increased ΔRR regardless of the REC criteria (Figure 4).

**Figure 4.**
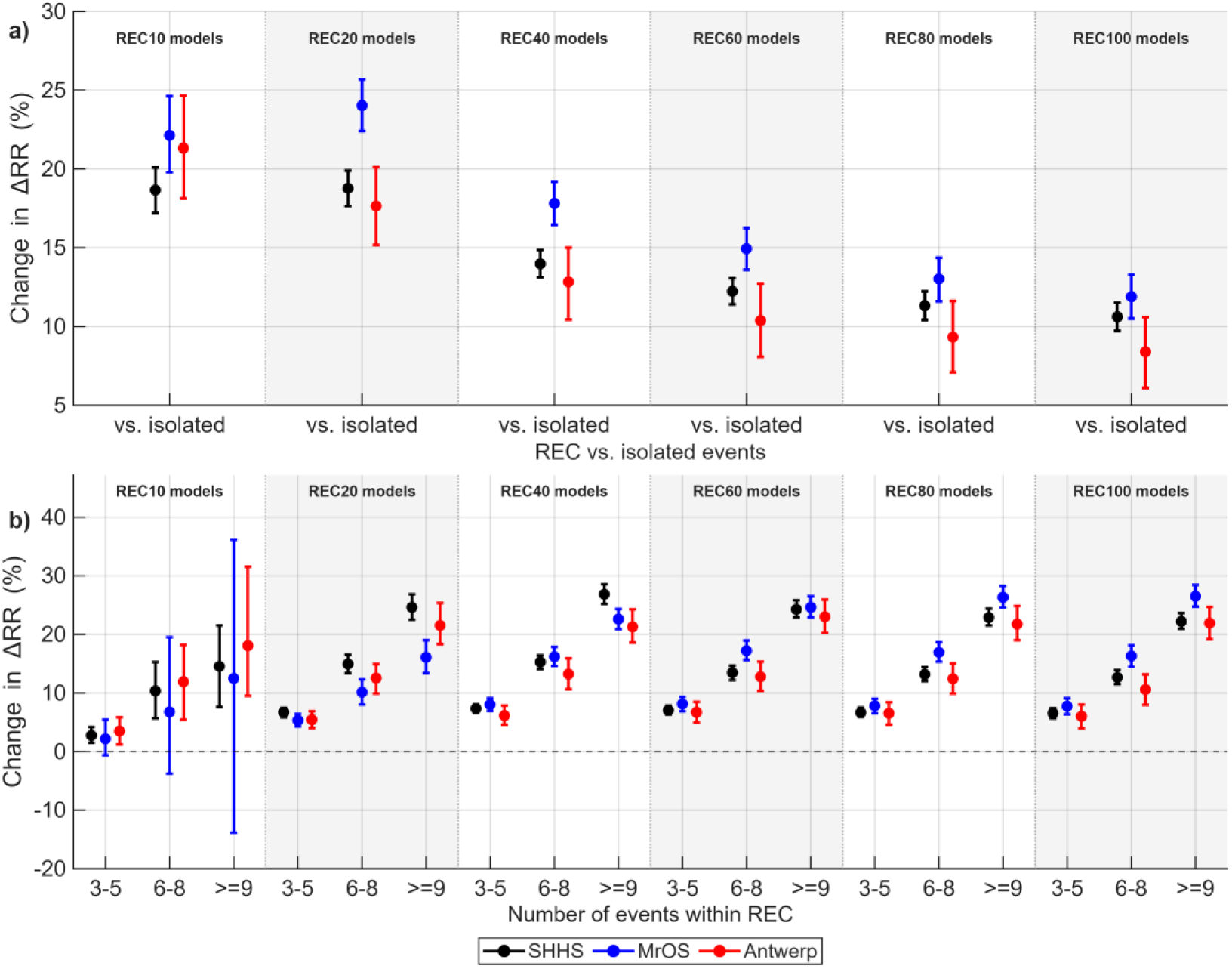
Forest plot of linear mixed-effect models showing the effect of respiratory events clusters (RECs) on ΔRR compared to isolated events across different datasets. Each column, separated by alternating shading, corresponds to one clustering threshold, analyzed as a separate linear mixed-effects model containing only the RECs defined by that threshold together with isolated events. (a) RECs versus isolated events and (b) Effect of the number of events within RECs. ΔRR values were transformed to represent percentage change. Models were adjusted for cardiovascular diseases, cerebrovascular diseases, comorbidities, and medications (for complete models, see Supplementary Tables S1, S2, and S3). REC categories were considered categorical variables with isolated events as the reference. Number of events within clusters was a categorical variable with isolated events or clustered events with 2 events as the reference. The 95% confidence intervals (CIs) were adjusted after bootstrapping. Patients’ identifiers were included in the model as a random effect.

**Table 2.** Number of respiratory events clusters and isolated events utilized in mixed-effect modeling.

| **Category** |  | **Antwerp** | **MrOS** | **SHHS** | **Category** |  | **Antwerp** | **MrOS** | **SHHS** |
|---|---|---|---|---|---|---|---|---|---|
| **REC10** | Overall | 7,522 | 10,329 | 32,504 | **REC60** | Overall | 12,332 | 45,934 | 78,642 |
|  | *n* < 3 | 5,407 | 8,755 | 25,209 |  | *n* < 3 | 3,952 | 16,446 | 33,652 |
|  | 3 ≤ *n* ≤ 5 | 1,806 | 1,493 | 6,687 |  | 3 ≤ *n* ≤ 5 | 4,434 | 16,698 | 28,335 |
|  | 6 ≤ *n* ≤ 8 | 206 | 66 | 454 |  | 6 ≤ *n* ≤ 8 | 1,496 | 5,326 | 7,475 |
|  | *n* > 8 | 103 | 15 | 154 |  | *n* > 8 | 2,450 | 7,464 | 9,180 |
| **REC20** | Overall | 15,671 | 45,811 | 75,501 | **REC80** | Overall | 10,888 | 41,236 | 73,302 |
|  | n < 3 | 7,662 | 27,646 | 45,323 |  | *n* < 3 | 3,179 | 13,585 | 29,320 |
|  | 3 ≤ *n* ≤ 5 | 5,522 | 14,469 | 23,915 |  | 3 ≤ *n* ≤ 5 | 3,820 | 14,538 | 26,212 |
|  | 6 ≤ *n* ≤ 8 | 1,290 | 2,272 | 3,776 |  | 6 ≤ *n* ≤ 8 | 1,341 | 4,964 | 7,382 |
|  | *n* > 8 | 1,197 | 1,428 | 2,487 |  | *n* > 8 | 2,548 | 8,149 | 10,388 |
| **REC40** | Overall | 14,144 | 51,116 | 84,681 | **REC100** | Overall | 9,861 | 37,472 | 68,784 |
|  | *n* < 3 | 5,065 | 20,750 | 40,224 |  | *n* < 3 | 2,688 | 11,493 | 26,118 |
|  | 3 ≤ *n* ≤ 5 | 5,245 | 18,875 | 30,352 |  | 3 ≤ *n* ≤ 5 | 3,313 | 12,920 | 24,395 |
|  | 6 ≤ *n* ≤ 8 | 1,594 | 5,411 | 7,118 |  | 6 ≤ *n* ≤ 8 | 1,264 | 4,512 | 7,166 |
|  | *n* > 8 | 2,204 | 6,080 | 6,987 |  | *n* > 8 | 2,596 | 8,547 | 11,105 |
| **Number of Isolated events in total** |  | 6,467 | 27,700 | 73,803 | **Number all events** |  | 76,885 | 259,598 | 487,217 |

n = number of events within clusters. RECx = respiratory events clusters defined by an x-second threshold.

### Clustered events and the risk of MACE and CV mortality

From 4857 SHHS participants with endpoint information available, 1307 had MACE and 348 died from CV diseases during the follow-up of 10.7 ± 3.1 years (Table 3). Compared with the overall SHHS population, patients in MACE and CV mortality groups were older and had higher NREC values compared to patients with no MACE or no CV mortality (Table 3).

**Table 3.**
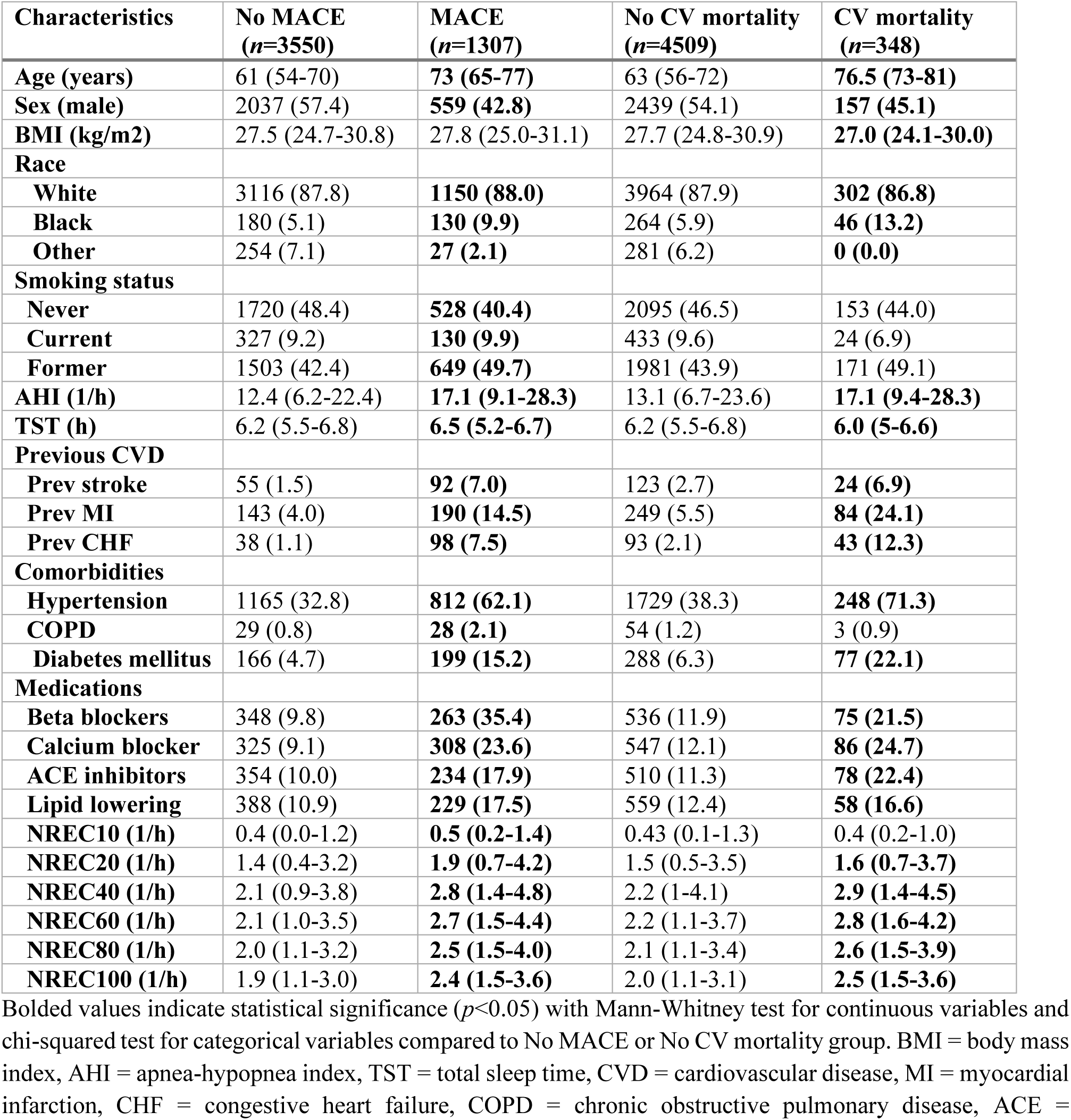
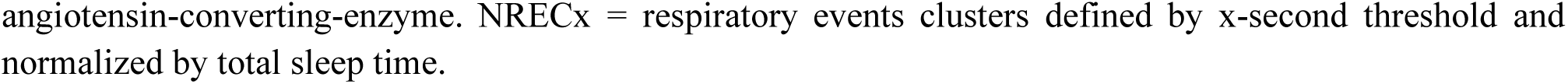
SHHS participant characteristics in major adverse cardiovascular events (MACE) and cardiovascular (CV) mortality groups. Values are presented as counts (%) or median (interquartile range) where appropriate.

Unadjusted cumulative incidence survival analysis showed distinct separation between quartiles for all NRECs definitions, except for NREC10 (Supplementary Figure S4). For CV mortality, only NREC40 and NREC60 showed consistent separation between quartiles (Supplementary Figure S5). Among the six NREC categories, NREC40 and NREC60 demonstrated the clearest unadjusted risk separation for both MACE and CV.

Cox proportional hazards models showed that NREC40 was significantly associated with MACE and CV mortality in both unadjusted and fully adjusted models (Table 4). However, NREC40 hazard ratios (HRs) between quartiles did not increase monotonically in the fully adjusted model from Q2 toward Q4 with the highest HR observed in Q2 (HR [95% CI]: 1.37 [1.15, 1.63] for MACE and 1.82 [1.27, 2.60] for CV mortality). Dichotomizing the NREC40 also showed significant HRs for both MACE (1.32 [1.13, 1.53]) and CV mortality (1.63 [1.18, 2.25]). HRs for all covariates in the NREC40 model are presented in Supplemental Table S4 and quartile-based participant characteristics in Supplementary Table S5.

**Table 4.**
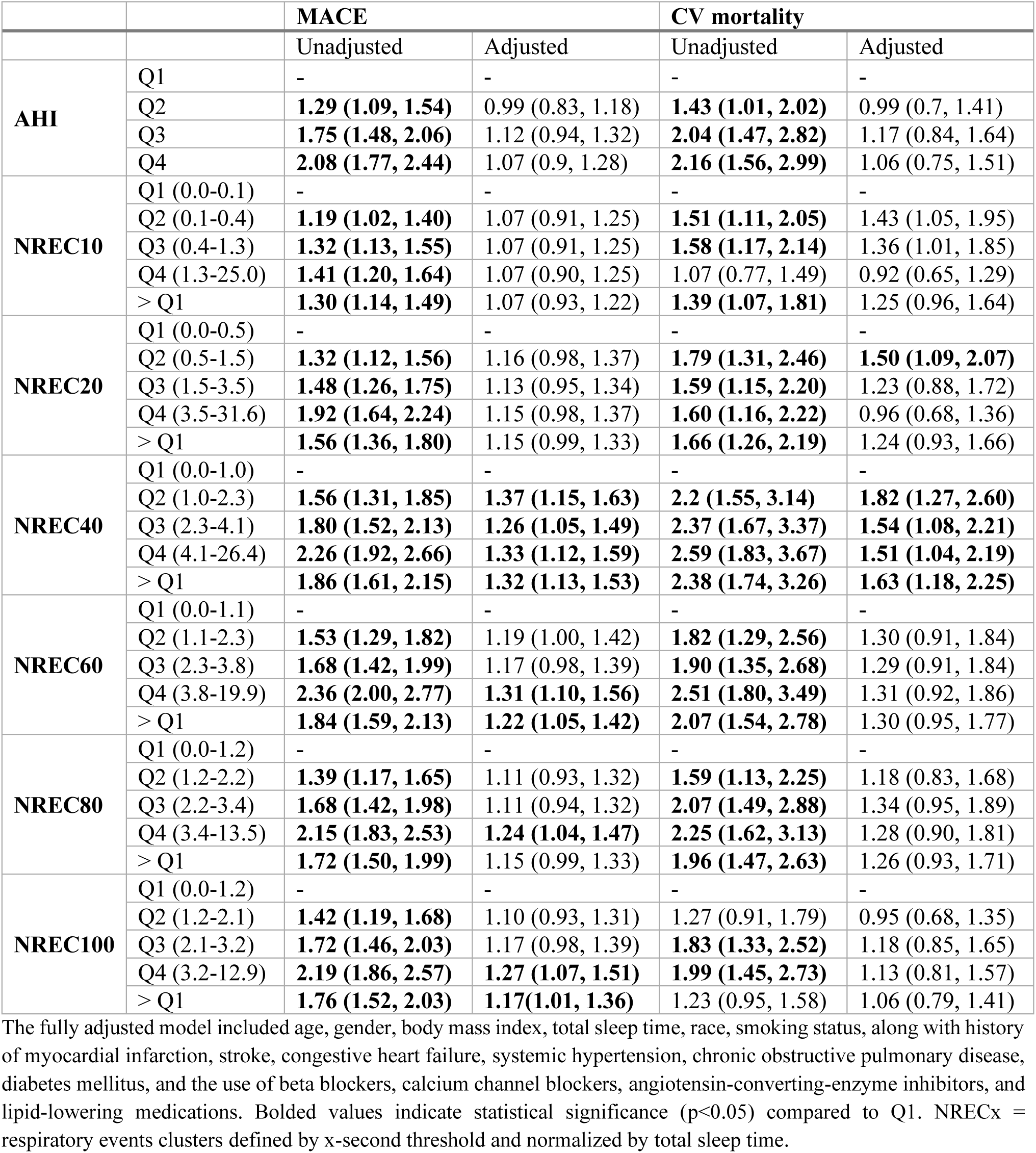
Association of respiratory events clusters and AHI with major adverse cardiovascular events (MACE) and cardiovascular (CV) mortality. Hazard ratios are calculated using Cox proportional hazards models.

In unadjusted models, other NRECs than NREC40 also showed significantly increased risk in most of the quartiles and dichotomized categories for MACE and CV mortality (Table 4). However, these associations diminished in the adjusted models. Due to the high correlation between AHI and NRECs (Figure S6), AHI was not included in the models at the same time as NRECs but modeled separately.

In the unadjusted models, AHI was significantly associated with MACE and CV mortality. However, these associations diminished in adjusted models in NRECs other than NREC40 (Table 4). Adding the AHI did not improve model fit compared to model compared to the covariate-only model for either endpoint, whereas NREC40 improved model fit for both MACE and CV mortality (Supplementary Table S6). In unadjusted analyses, NREC40 was associated with higher HRs compared to AHI for both MACE and CV mortality.

In exploratory analysis, we treated the most significant NREC, i.e. NREC40, as a continuous linear variable and as a quadratic term. The linear NREC40 was associated with MACE, with an HR of 1.04 (1.01, 1.06) per 1-unit increase. In the model with both linear and quadratic NREC40 terms, the quadratic term suggested possible curvature, although the magnitude of the effect was small (1.001 [1.001, 1.008], Supplemental Table S7). For CV mortality, neither the linear nor quadratic continuous variable showed clear evidence of association (Supplemental Table S7). The functional form of the NREC40 variable did not provide strong evidence that a smooth spline-based model should replace the categorical exposure specification (Supplemental Figure S7). The categorical model showed better model fit than the linear and spline specifications with the pattern suggesting separation of the lowest quartile from the higher quartiles rather than a strictly monotonic dose-response (Supplemental Figure S7). When non-CVD related mortality was considered as a competing risk for both MACE and CV mortality, Fine-Gray models indicated similar estimates to the primary Cox model for NREC40 quartiles (Table S8).

## Discussion

In this study, we investigated the effects of temporal proximity of OSA-related respiratory events on cardiac response and whether temporal formation of nocturnal respiratory events can predict MACE or CV mortality in OSA patients. We utilized different time interval thresholds to define temporal clustering of respiratory events during sleep to explore whether the formation of respiratory events in close succession leads to altered cardiac responses (as quantified by changes in instantaneous heart rate). Using data from multiple datasets, we demonstrated that cardiac responses to respiratory events are significantly elevated when events occur in proximity compared to when events are isolated. We further demonstrated that a metric representing temporal clustering of respiratory events were associated with MACE and CV mortality in the SHHS dataset. These associations persist even after adjustment for multiple confounding factors, comorbidities, and medication. However, the traditional OSA severity metric (AHI) was not associated with MACE or CV mortality when adjusted with multiple factors. These findings highlight the importance of considering the temporal formation of respiratory events in OSA-related risk stratification, as opposed to simply considering the rate of events during sleep.

The AHI represents the average frequency of respiratory events during sleep, while sleep can involve periods of stable breathing and periods of recurring respiratory events. It has been previously observed that the intra-night variation in the frequency and duration of respiratory events varies hour by hour, with increasing measures of AHI increasing towards the morning hours [27]. The tendency to respiratory event clustering is increased by several factors that contribute to post apneic hyperventilation including arousal and sympathetic excitation [28–30]. These factors can be followed by a progressive decrease in respiratory drive associated with diminished ventilation and upper airway dilating muscle contraction predisposing to further apnea, which is influenced by ventilatory control instability (loop gain) and diminished carbon dioxide in blood. Recurring apneas are more likely to occur when these physiological factors are more pronounced resulting in exaggerated swings in respiratory drive [28–30]. In addition, reduced muscle tone in REM sleep and airway narrowing during supine position may create transient changes in these pathophysiological traits leading to periods of increased vulnerability to repeated respiratory events [29]. Together, these mechanisms may explain the occurrence of respiratory events in close succession and indicate why metrics representing clustered events capture different aspects of OSA pathophysiology and provide information beyond the AHI.

Nocturnal respiratory events are associated with distinct alterations in cardiac activity, including cyclic autonomic changes characterized by decreased heart rate within events (reflecting parasympathetic excitation) and increased heart rate at event termination (reflecting sympathetic excitation) [4, 6, 31]. These event-specific alterations in heart rate can be captured with ΔRR (i.e. the difference between maximum RR-intervals within events and minimum RR-intervals after events). The event-specific cardiac alterations are attributed to event-related physiological sequelae, including large negative intrathoracic swings during events, hypoxemia/hypercapnia, arousals, and consequent autonomic responses [32]. Less is known about the extent of cardiac activity alteration when events occur in close succession, while isolated events and modulators of its responses are more understood [31]. Our results revealed an altered cardiac response to events as a consequence of adjacency to events in a cluster (Figure 2), and clustered events consistently yielded higher ΔRRs compared to isolated events (Figure 3 and Figure 4). Our results corroborate previous findings regarding potentiated heart rate surges after repetitive respiratory events occurring within 25 seconds of the preceding event [7]. Additionally, our results indicate that clusters with a higher number of events led to even greater heart rate responses (Figure 4). Our observations suggest a possible cumulative effect of event adjacency on event-induced cardiac alterations.

The effect of event closeness on cardiac function can be due to incomplete oxygen saturation recovery and the presence of residual autonomic activity. When events occur in close proximity, oxygenation may not return to baseline before the next event begins, leading to the subsequent event beginning with lower oxygen reserves and reaching lower nadirs. These deeper desaturations may augment vagally mediated bradycardic responses during subsequent events [33], contributing to greater RR-interval prolongation within events. At the same time, sympathetic activation from preceding events may persist into subsequent events [34], allowing new event-related autonomic surges to occur on an already elevated autonomic background. Together, these can lead to elevated sympathetic activation after events, resulting in potentiated post-event RR shortening. Therefore, clustered events may amplify cardiac responses through hypoxic stress and augmented sympathetic activation. This is consistent with our observation of increased within-event RR-intervals when events occur in close adjacency (events with <10 and 10-20 seconds to next event, Figure 2) and more marked post-event RR-interval shortening (events with 20-40 seconds to next event, Figure 2). Interestingly, when events occurred very close together (<10 seconds) the occurrence of the subsequent event diminishes post-event heart rate acceleration. With increasing time intervals up to 40 seconds the post-event RR shortening potentiated and with higher intervals between events, both within-event and post-event responses start to be similar within events (Figure 2). Furthermore, ΔRR measures in different RECs showed that clustered events defined with 10- and 20-second criteria (i.e. REC10 and REC20) had the highest ΔRRs, while longer intervals between events decreased the mean ΔRR (Figure 3). This indicates that longer recovery times between events can reduce the mean ΔRR within clusters. On the other hand, higher ΔRR values in clusters containing more events (Figure 3) may indicate an accumulated effect of event proximity, in line with a potential autonomic carryover effect. Therefore, the effect of event proximity may reflect at least two non-mutually exclusive mechanisms including physiological carryover from a preceding event and interruption of normal cardiovascular recovery by the subsequent event.

Elevated cardiac response in clustered events hints at the potential utilization of metrics representing clustered events for OSA-related CV risk stratification. The temporal formation of respiratory events has been largely overlooked in constructs describing the pathophysiology of OSA. However, a recent study presented a significant association of respiratory event regularity, utilizing time intervals between events, with CV disease and mortality [18]. Elevated cardiac responses to nocturnal respiratory events are shown to be associated with atrial fibrillation, MACE, CV mortality, and all-cause mortality in OSA patients [16, 17, 35]. Our observation of elevated cardiac responses in clustered events in three independent datasets indicated that clustered events can be representative of high-response respiratory events without needing to engage detailed ECG analysis.

In addition, our results showed that metrics representing clustered events were associated with increased MACE and CV mortality in the SHHS dataset even after adjustment for multiple confounding factors (Table 4). An interesting distinction emerged between the temporal scale associated with the largest acute cardiac response and that associated with long-term cardiovascular risk. Although the largest ΔRR responses were observed for the most temporally restrictive clustered event criteria (i.e. REC10 and REC20), NREC40 was most consistently associated with both MACE and CV mortality after multivariable adjustment (Table 4). The NREC40 also showed higher HRs for MACE and CV mortality compared to the AHI. This suggests that respiratory events occurring within approximately 40 seconds of each other may represent a clinically relevant clustering threshold for CV risk stratification. This is supported by the observation of potentiated within-event RR prolongation and post-event RR shortening in events with up to 40 seconds distance to their subsequent events (Figure 2). Moreover, the prognostic value of NREC40 might arise because clustering at this threshold preferentially identifies patients with high loop gain. The weaker associations observed for stricter clustering definitions may reflect their lower prevalence and reduced statistical stability, whereas NREC40 may provide a balance between capturing physiologically meaningful event adjacency while retaining sufficient exposure variability at the patient level.

Although NREC40 was significantly associated with CV risk, the HRs did not increase monotonically across quartiles. The highest HRs were observed in Q2 for both MACE and CV mortality. suggesting a potential threshold-like association, whereby risk increases once clustered-event burden exceeds a low-exposure range. Consistent with this interpretation, dichotomized analyses showed significant associations between NREC40 and both MACE and CV mortality (Table 4). These findings suggest that having more than one NREC40 event per hour of sleep (Table 4, Supplementary Figure S7) may identify patients at increased CV risk. However, because this threshold was derived from quartile-based cutoffs in the SHHS dataset, its generalizability should be evaluated in independent datasets. Nonetheless, our results showed that a simple count of respiratory events clusters identified patients at elevated CV risk using information already available in routinely scored PSGs. Clinically, this could support prioritization of treatment and cardiovascular follow-up in patients whose conventional severity classification would not otherwise indicate elevated risk.

This study is not without limitations. Respiratory events in the three cohorts were scored by different centers using the prevailing criteria at the time of recordings. Although hypopnea criteria were harmonized at the analysis stage, it was not possible to control the residual differences in event detection between cohorts. Calculating RECs requires prior manual scoring of events and total sleep time. Further studies with fully automated methods to capture clustered event burden are required. Additionally, further understanding of the characteristics of events within clusters are needed, including factors such as arousals, oxygen desaturation, sleep stages, sleeping position, event duration, and event types. Moreover, due to the high correlation between the AHI and NREC metrics, the potential added value of the NREC to the AHI could not be investigated, and for this reason the present findings do not confirm the increased prognostic value of NREC beyond AHI directly. Rather, the findings suggest that the temporal organization of respiratory events captures a clinically relevant dimension of OSA that is not explicitly represented by event frequency alone. Furthermore, we explored the potential usability of the NREC metrics in a single dataset. The generalizability and heterogeneity of NREC metrics and further understanding regarding its potential threshold behavior need to be evaluated in other datasets.

## Conclusion

This study demonstrated that temporal adjacency of respiratory events is associated with amplified cardiac responses, with greater responses observed in clusters containing larger numbers of events. In addition, higher burden of temporally clustered respiratory events was associated with MACE and CV mortality in OSA patients. These findings suggest that temporal organization of respiratory events may represent a clinically relevant phenotypic dimension of OSA that is not captured by event frequency alone. Further studies are needed to confirm the reproducibility, optimal definition, and incremental prognostic value of temporal clustering metrics.

## Acknowledgements

The National Heart, Lung, and Blood Institute provided funding for the ancillary MrOS Sleep Study, “Outcomes of Sleep Disorders in Older Men,” under the following grant numbers: R01 HL071194, R01 HL070848, R01 HL070847, R01 HL070842, R01 HL070841, R01 HL070837, R01 HL070838, and R01 HL070839. The Sleep Heart Health Study (SHHS) was supported by National Heart, Lung, and Blood Institute cooperative agreements U01HL53916 (University of California, Davis), U01HL53931 (New York University), U01HL53934 (University of Minnesota), U01HL53937 and U01HL64360 (Johns Hopkins University), U01HL53938 (University of Arizona), U01HL53940 (University of Washington), U01HL53941 (Boston University), and U01HL63463 (Case Western Reserve University). The National Sleep Research Resource was supported by the National Heart, Lung, and Blood Institute (R24 HL114473, 75N92019R002). Generative AI (Claude, Anthropic) was used during the preparation of this manuscript for language editing only. All scientific content was developed by the authors, and all text was reviewed and verified by the authors, who take full responsibility for the content of the publication.

## Authors contribution

S.E., M.B., T.L. and S.K. conceived and designed research; S.E. analyzed data, prepared figures and drafted the manuscript; All authors interpreted results, edited, revised and approved final version of the manuscript.

## Data availability

Data related to SHHS and MrOS are obtainable from NSRR website (https://sleepdata.org/) with the permission of the NSRR. For access to the Antwerp data inquire through.

## Code availability

Code for calculating RECs from scored polysomnography will be made available from the corresponding author upon request following peer-reviewed publication of this work.

