## Supplemental material for "Temporal clustering of respiratory events is associated with major adverse cardiovascular events and cardiovascular mortality in patients with obstructive sleep apnea"

**Corresponding author:**

Serajeddin Ebrahimian, Ph.D.

serajeddin.ebrahimian@uef.fi

Tel: +358458092688

**Table S1**. Estimates (bootstrapped 95% confidence intervals) of the mixed effect modeling for the Antwerp dataset. The dependent variable of the model (ΔRR) was log-transformed. Estimate values are transformed to represent percentage change.

| Variable | Estimates (Bootstrapped 95% confidence intervals) | | | | | |
| --- | --- | --- | --- | --- | --- | --- |
|  | REC10 model | REC20 model | REC40 model | REC60 model | REC80 model | REC100 model |
| Fixed effects: cluster characteristics | | | | | | |
| Clustered vs isolated | 21.3 (18.1, 24.7) | 17.6 (15.2, 20.1) | 12.8 (10.4, 15.0) | 10.4 (8.1, 12.7) | 9.3 (7.1, 11.6) | 8.4 (6.1, 10.6) |
| Events 3-5 | 3.5 (1.2, 5.9) | 5.4 (4.0, 6.9) | 6.1 (4.6, 7.9) | 6.7 (5.0, 8.5) | 6.5 (4.6, 8.4) | 6.0 (4.0, 8.0) |
| Events 6-8 | 11.9 (5.4, 18.2) | 12.5 (9.9, 14.9) | 13.2 (10.7, 15.9) | 12.7 (10.3, 15.4) | 12.4 (9.9, 15.0) | 10.6 (8.0, 13.2) |
| Events >=9 | 18.1 (9.5, 31.5) | 21.5 (18.3, 25.3) | 21.3 (18.6, 24.3) | 23.0 (20.3, 25.9) | 21.8 (19.0, 24.8) | 21.9 (19.2, 24.7) |
| Fixed effects: covariates | | | | | | |
| Age, per year | -1.2 (-1.5, -0.8) | -1.1 (-1.4, -0.8) | -1.1 (-1.4, -0.7) | -1.1 (-1.4, -0.8) | -1.1 (-1.4, -0.8) | -1.1 (-1.4, -0.8) |
| BMI, per kg/m2 | 0.4 (-0.3, 1.1) | 0.4 (-0.3, 1.0) | 0.3 (-0.4, 1.0) | 0.3 (-0.3, 0.9) | 0.3 (-0.4, 0.9) | 0.4 (-0.3, 1.0) |
| Sex, male vs female | 15.0 (6.1, 24.2) | 14.9 (6.2, 24.3) | 13.4 (5.1, 22.2) | 13.0 (4.8, 22.3) | 13.3 (5.2, 22.8) | 13.2 (5.2, 22.9) |
| Pre-cluster RR, per ms | 0.1 (0.1, 0.1) | 0.1 (0.1, 0.1) | 0.1 (0.1, 0.1) | 0.1 (0.1, 0.1) | 0.1 (0.1, 0.1) | 0.1 (0.1, 0.1) |
| Cardiovascular disease | 6.7 (-7.4, 23.3) | 5.0 (-8.5, 20.5) | 5.5 (-7.9, 20.2) | 6.1 (-7.2, 21.4) | 6.4 (-7.0, 21.8) | 6.7 (-6.8, 21.9) |
| Cerebrovascular disease | -16.5 (-45.2, 22.5) | -16.5 (-46.3, 21.9) | -18.3 (-46.6, 18.9) | -19.0 (-46.1, 21.1) | -19.8 (-46.9, 19.1) | -19.4 (-46.6, 19.0) |
| Comorbidities | -1.5 (-9.2, 6.1) | -1.6 (-8.9, 6.0) | -2.4 (-9.5, 4.8) | -2.3 (-9.8, 5.9) | -2.4 (-9.7, 5.8) | -2.3 (-9.7, 5.5) |
| Cardiovascular medication | 1.4 (-8.8, 13.8) | 0.8 (-9.7, 12.3) | 0.8 (-9.4, 12.0) | 0.8 (-8.9, 12.6) | 0.6 (-9.3, 12.5) | 0.1 (-9.9, 12.0) |
| Random effects (log scale) | | | | | | |
| Patient SD | 0.429 | 0.418 | 0.409 | 0.406 | 0.406 | 0.405 |
| Residual SD | 0.443 | 0.409 | 0.407 | 0.411 | 0.413 | 0.416 |
| ICC | 0.484 | 0.510 | 0.502 | 0.495 | 0.491 | 0.487 |

CV diseases included ischemic heart disease, left ventricular hypertrophy, valvular heart disease, myocardial infarction, cardiac failure, or coronary artery bypass graft surgery. Comorbidities include systemic hypertension, diabetes mellitus, asthma, or chronic obstructive pulmonary disease. Medications include beta blockers or calcium channel blockers. BMI = body mass index, TIA = transient ischemic attack, CV = cardiovascular, RECx = respiratory events clusters defined by x-second threshold, CI = confidence interval, SD = standard deviation, ICC = interclass correlation coefficient.

**Table S2**. Estimates (bootstrapped 95% confidence intervals) of the mixed effect modeling for the MrOS dataset. The model outcome was log-transformed. Estimate values transformed to represent percentage change.

| Variable | Estimates (Bootstrapped 95% confidence intervals) | | | | | |
| --- | --- | --- | --- | --- | --- | --- |
|  | REC10 model | REC20 model | REC40 model | REC60 model | REC80 model | REC100 model |
| Fixed effects: cluster characteristics | | | | | | |
| Clustered vs isolated | 22.1 (19.8, 24.6) | 24.0 (22.4, 25.7) | 17.8 (16.4, 19.2) | 14.9 (13.6, 16.2) | 13.0 (11.6, 14.4) | 11.9 (10.5, 13.3) |
| Events 3-5 | 2.2 (-0.6, 5.4) | 5.4 (4.3, 6.4) | 8.0 (7.0, 9.1) | 8.1 (6.9, 9.3) | 7.8 (6.5, 9.0) | 7.7 (6.4, 9.1) |
| Events 6-8 | 6.8 (-3.8, 19.5) | 10.1 (8.0, 12.3) | 16.2 (14.6, 17.9) | 17.2 (15.6, 19.0) | 16.9 (15.3, 18.7) | 16.3 (14.5, 18.1) |
| Events >=9 | 12.5 (-13.9, 36.2) | 16.1 (13.4, 19.0) | 22.6 (20.9, 24.4) | 24.6 (22.9, 26.5) | 26.3 (24.6, 28.3) | 26.5 (24.8, 28.5) |
| Fixed effects: covariates | | | | | | |
| Age, per year | 1.3 (0.8, 1.8) | 1.3 (0.8, 1.8) | 1.3 (0.8, 1.8) | 1.3 (0.9, 1.8) | 1.3 (0.9, 1.8) | 1.3 (0.9, 1.8) |
| BMI, per kg/m2 | -0.1 (-0.8, 0.7) | 0.0 (-0.6, 0.7) | 0.0 (-0.7, 0.7) | 0.0 (-0.6, 0.7) | -0.0 (-0.7, 0.6) | -0.1 (-0.7, 0.6) |
| Sex, male vs female | — | — | — | — | — | — |
| Pre-cluster RR, per ms | 0.1 (0.1, 0.1) | 0.1 (0.1, 0.1) | 0.1 (0.1, 0.1) | 0.1 (0.1, 0.1) | 0.1 (0.1, 0.1) | 0.1 (0.1, 0.1) |
| Cardiovascular disease | -0.6 (-6.6, 5.0) | 0.5 (-4.8, 6.4) | -0.2 (-5.2, 5.3) | -0.5 (-5.5, 5.1) | -0.5 (-5.5, 5.1) | -0.8 (-5.8, 4.7) |
| Cerebrovascular disease | 2.2 (-6.5, 12.2) | 4.0 (-5.1, 13.7) | 3.3 (-5.4, 12.4) | 3.1 (-5.5, 12.3) | 2.8 (-5.5, 12.1) | 2.6 (-5.9, 11.9) |
| Comorbidities | -1.3 (-6.5, 4.5) | -0.8 (-5.9, 4.5) | -0.7 (-5.8, 4.4) | -0.8 (-5.8, 4.5) | -0.9 (-6.0, 4.4) | -0.8 (-5.9, 4.3) |
| Cardiovascular medication | -4.7 (-10.3, 1.4) | -4.6 (-9.9, 1.9) | -4.3 (-9.9, 1.8) | -4.3 (-9.8, 1.8) | -4.1 (-9.5, 2.0) | -4.0 (-9.5, 2.1) |
| Random effects (log scale) | | | | | | |
| Patient SD | 0.617 | 0.606 | 0.600 | 0.600 | 0.599 | 0.599 |
| Residual SD | 0.628 | 0.548 | 0.536 | 0.540 | 0.546 | 0.549 |
| ICC | 0.491 | 0.550 | 0.556 | 0.553 | 0.546 | 0.543 |

CV diseases included coronary heart disease, peripheral arterial disease, valvular heart disease, angina, congestive heart failure, myocardial infarction, coronary artery bypass graft surgery. Comorbidities include systemic hypertension, diabetes mellitus, asthma, or chronic obstructive pulmonary disease. Medications include beta blockers or calcium channel blockers. BMI = body mass index, TIA = transient ischemic attack, CV = cardiovascular, RECx = respiratory events clusters defined by x-second threshold, CI = confidence interval, SD = standard deviation, ICC = interclass correlation coefficient.

**Table S3**. Estimates (bootstrapped 95% confidence intervals) of the mixed effect modeling for the SHHS dataset. Model outcome was log-transformed. Estimate values transformed to represent percentage change.

| Variable | Estimates (Bootstrapped 95% confidence intervals) | | | | | |
| --- | --- | --- | --- | --- | --- | --- |
|  | REC10 model | REC20 model | REC40 model | REC60 model | REC80 model | REC100 model |
| Fixed effects: cluster characteristics | | | | | | |
| Clustered vs isolated | 18.7 (17.2, 20.1) | 18.8 (17.6, 19.9) | 14.0 (13.1, 14.9) | 12.2 (11.4, 13.1) | 11.3 (10.4, 12.2) | 10.6 (9.7, 11.5) |
| Events 3-5 | 2.8 (1.5, 4.2) | 6.7 (5.8, 7.5) | 7.3 (6.6, 8.1) | 7.1 (6.3, 7.9) | 6.7 (5.9, 7.5) | 6.5 (5.7, 7.4) |
| Events 6-8 | 10.4 (5.7, 15.3) | 14.9 (13.4, 16.5) | 15.3 (14.1, 16.4) | 13.5 (12.2, 14.7) | 13.2 (12.0, 14.4) | 12.7 (11.5, 13.9) |
| Events >=9 | 14.6 (7.6, 21.5) | 24.6 (22.5, 26.8) | 26.9 (25.2, 28.6) | 24.3 (22.9, 25.8) | 22.9 (21.5, 24.4) | 22.2 (21.0, 23.6) |
| Fixed effects: covariates | | | | | | |
| Age, per year | -0.6 (-0.7, -0.4) | -0.5 (-0.6, -0.3) | -0.5 (-0.6, -0.3) | -0.5 (-0.6, -0.4) | -0.5 (-0.6, -0.4) | -0.5 (-0.6, -0.4) |
| BMI, per kg/m2 | 0.1 (-0.2, 0.4) | -0.0 (-0.3, 0.3) | -0.0 (-0.3, 0.3) | 0.0 (-0.2, 0.3) | 0.0 (-0.2, 0.3) | 0.0 (-0.2, 0.3) |
| Sex, male vs female | 11.2 (8.1, 14.1) | 12.2 (9.3, 14.9) | 11.4 (8.3, 14.4) | 11.2 (8.2, 14.2) | 11.1 (8.2, 13.8) | 11.0 (8.1, 13.7) |
| Pre-cluster RR, per ms | 0.1 (0.1, 0.2) | 0.1 (0.1, 0.1) | 0.1 (0.1, 0.2) | 0.1 (0.1, 0.2) | 0.1 (0.1, 0.2) | 0.1 (0.1, 0.2) |
| Cardiovascular disease | 1.1 (-3.9, 6.3) | 1.0 (-3.9, 6.3) | 0.8 (-4.3, 5.8) | 1.1 (-4.0, 6.2) | 1.0 (-4.1, 6.3) | 1.1 (-4.0, 6.3) |
| Cerebrovascular disease | 10.1 (-1.3, 21.2) | 11.1 (-0.4, 23.4) | 11.1 (-0.8, 22.4) | 11.5 (-0.3, 22.7) | 11.1 (0.3, 23.1) | 11.3 (0.3, 23.3) |
| Comorbidities | -2.0 (-5.2, 1.4) | -1.6 (-4.7, 1.4) | -1.2 (-4.3, 2.1) | -1.1 (-4.1, 2.3) | -1.1 (-4.0, 2.2) | -0.9 (-3.8, 2.3) |
| Cardiovascular medication | -2.5 (-6.5, 1.6) | -2.8 (-6.8, 1.7) | -3.3 (-7.2, 0.8) | -3.5 (-7.4, 0.5) | -3.4 (-7.5, 0.5) | -3.5 (-7.6, 0.3) |
| Random effects (log scale) | | | | | | |
| Patient SD | 0.472 | 0.467 | 0.464 | 0.462 | 0.462 | 0.461 |
| Residual SD | 0.596 | 0.553 | 0.545 | 0.549 | 0.552 | 0.555 |
| ICC | 0.386 | 0.416 | 0.421 | 0.415 | 0.412 | 0.409 |

CV diseases included angina, heart failure, myocardial infarction, or coronary artery bypass graft surgery. Comorbidities include systemic hypertension, diabetes mellitus, asthma, or chronic obstructive pulmonary disease. Medications include beta blockers or calcium channel blockers. BMI = body mass index, TIA = transient ischemic attack, CV = cardiovascular, RECx = respiratory events clusters defined by x-second threshold, CI = confidence interval, SD = standard deviation, ICC = interclass correlation coefficient.

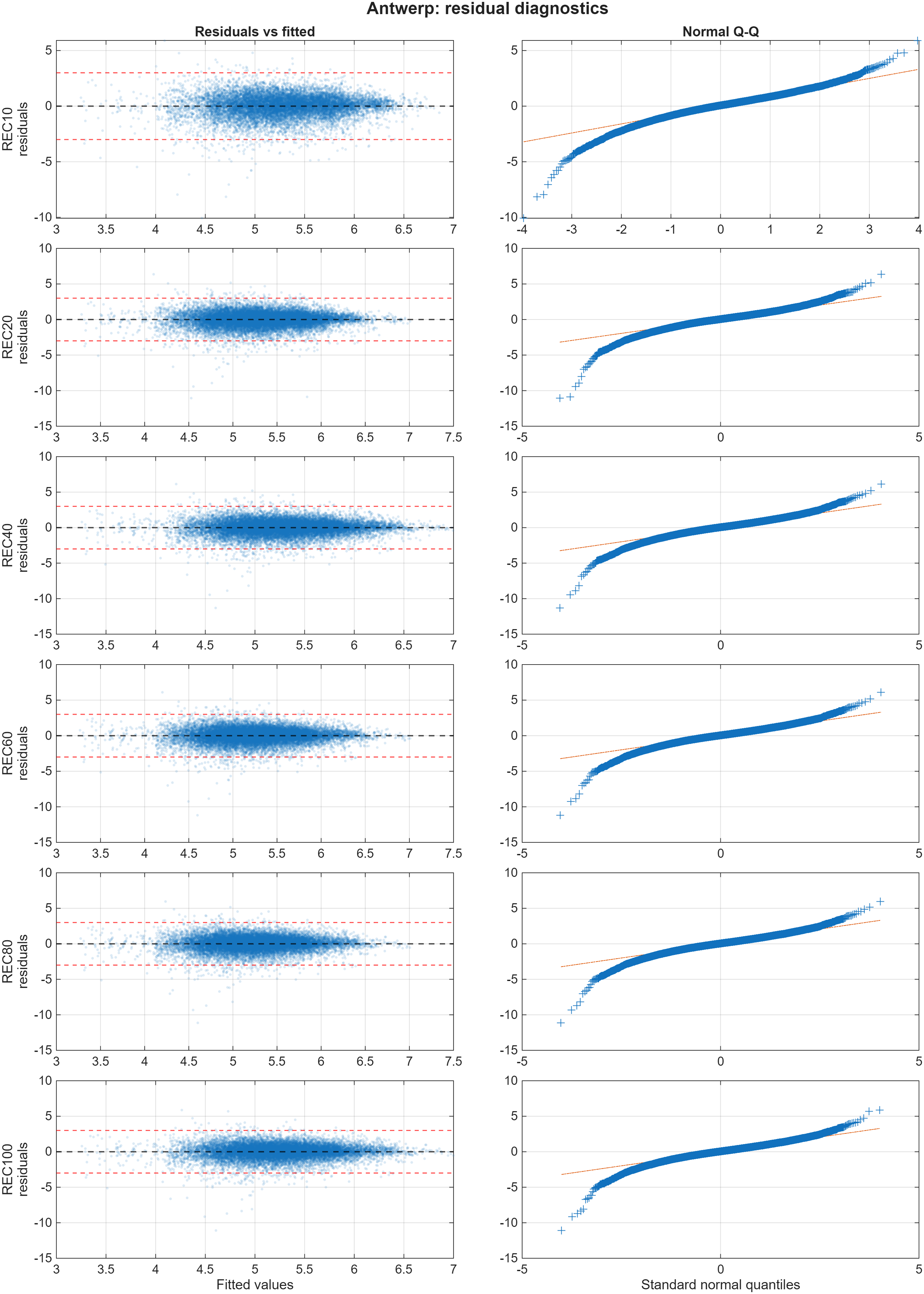

**Figure S1**. Residual vs. Fitted and Q-Q plots of linear mixed effect models for ΔRR values in Antwerp datasets.

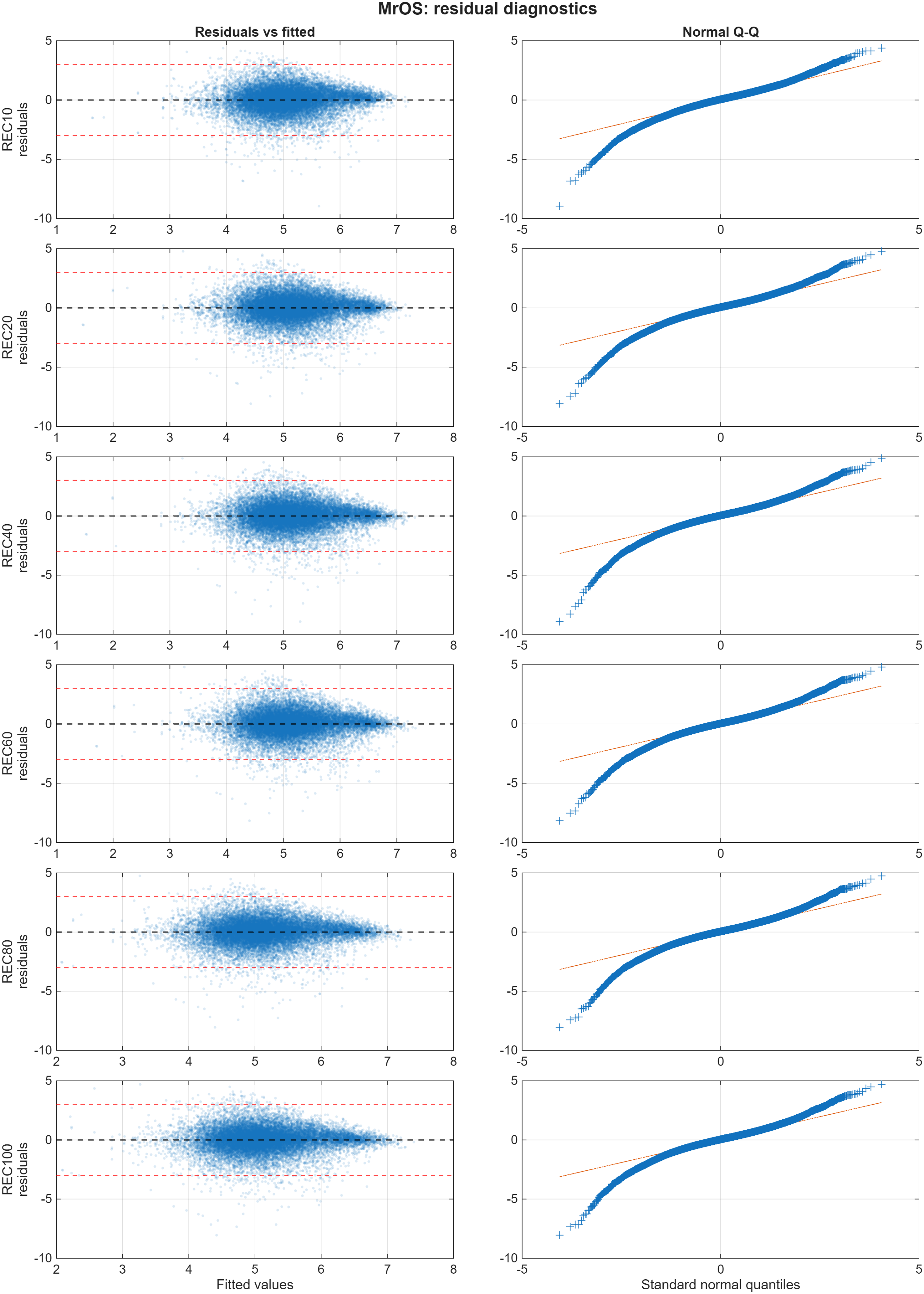

**Figure S2**. Residual vs. Fitted and Q-Q plots of linear mixed effect models for ΔRR MrOS datasets.

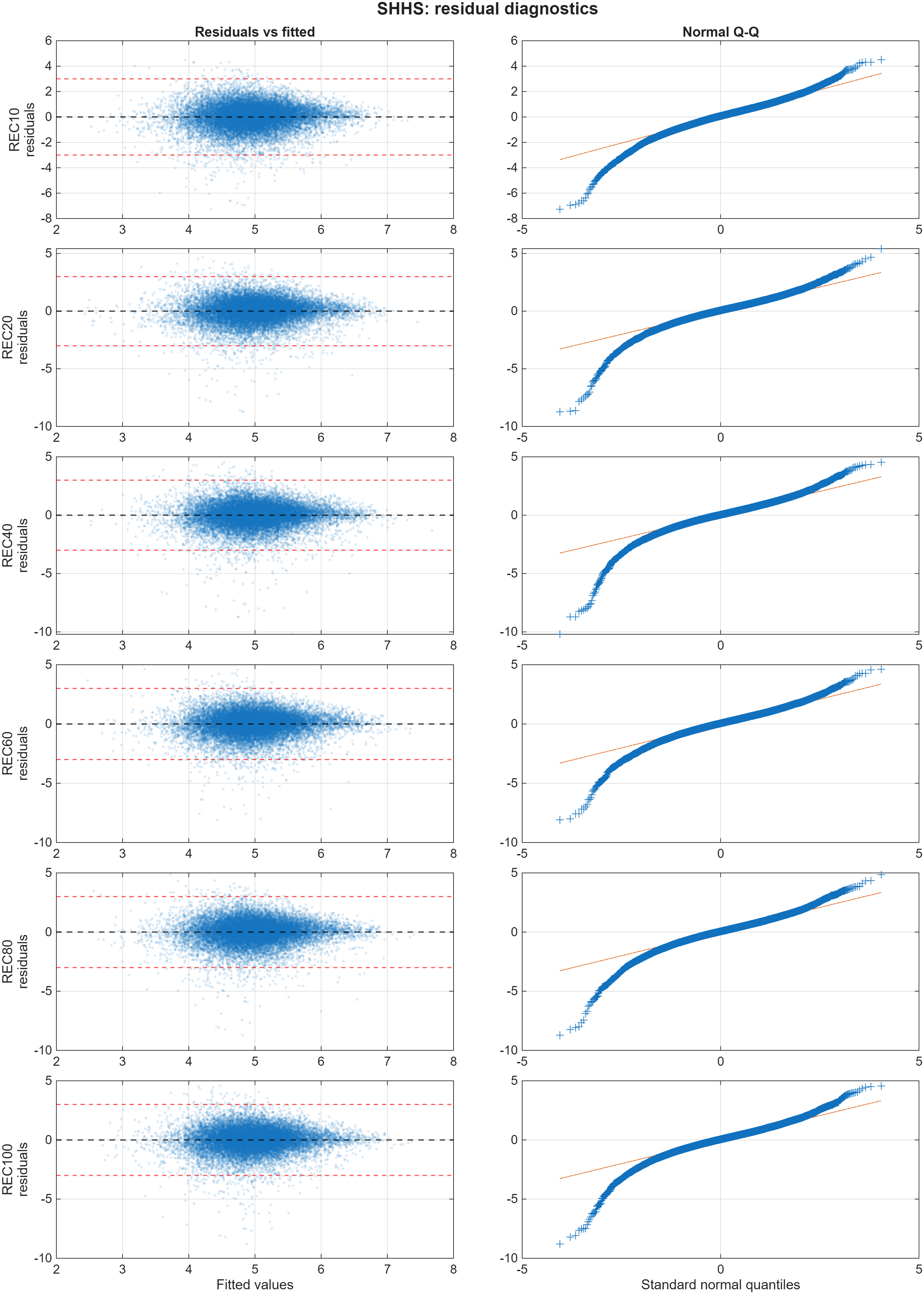

**Figure S3**. Residual vs. Fitted and Q-Q plots of linear mixed effect models for ΔRR values SHHS datasets.

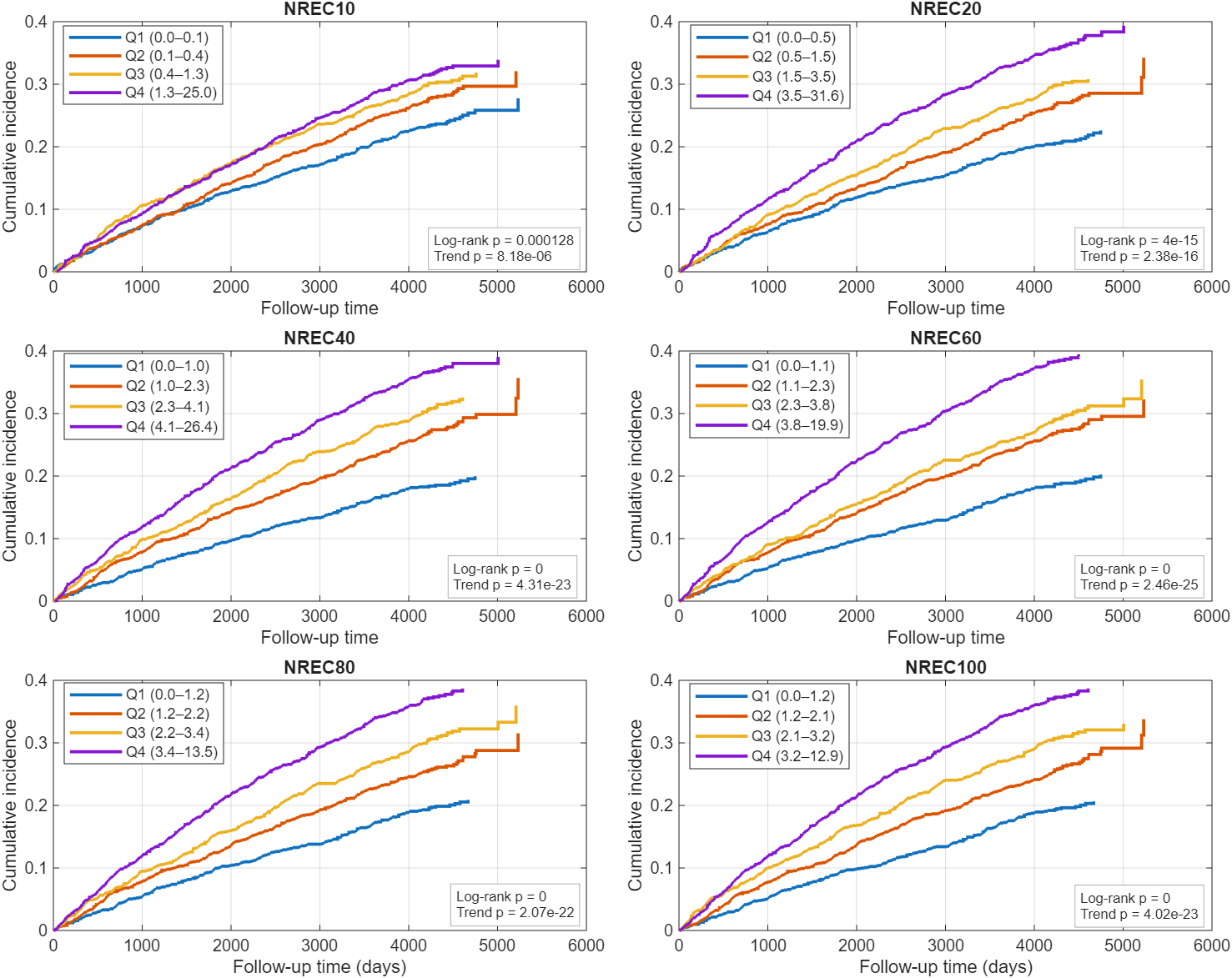

**Figure S4.** Cumulative incidence survival plots based on quartiles of NRECs for MACE. Q = quartile, MACE = major adverse cardiovascular events, NRECx = respiratory events clusters defined by x-second threshold and normalized by total sleep time.

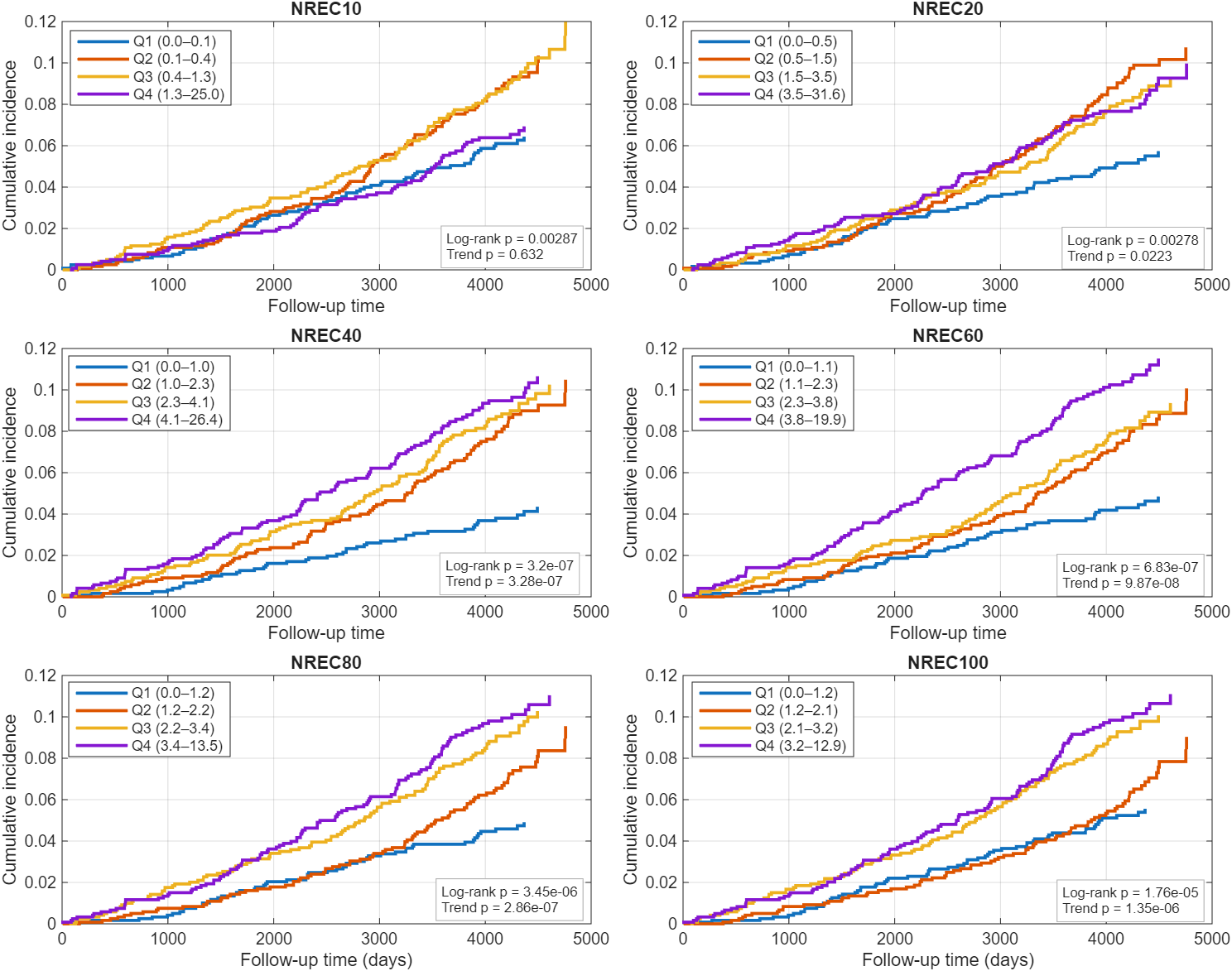

**Figure S5.** Cumulative incidence survival plots based on quartiles of NRECs for CV mortality. Q = quartile, CV = cardiovascular, NRECx = respiratory events clusters defined by x-second threshold and normalized by sleep time.

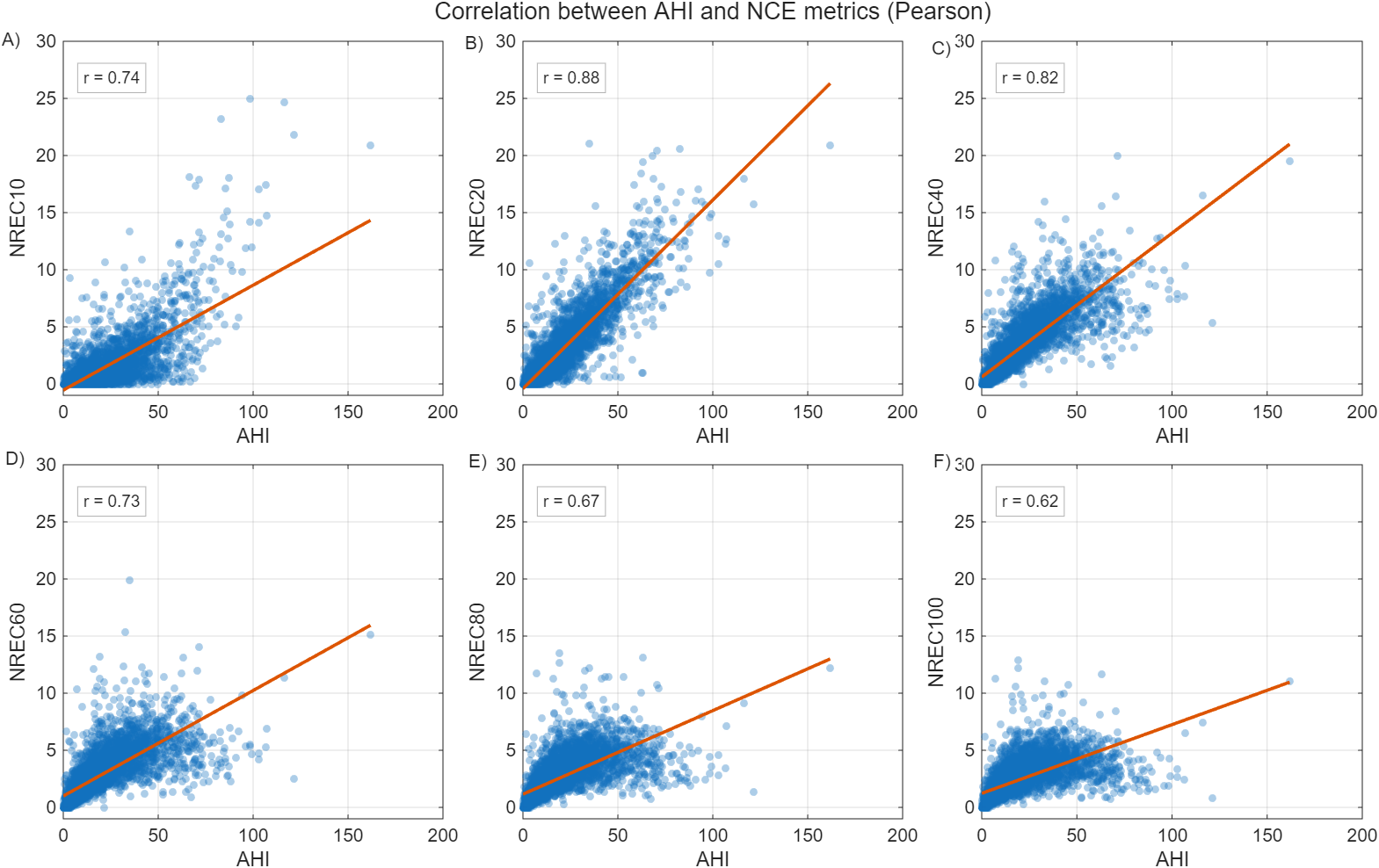

**Figure S6.** Correlation plots between the apnea/hypopnea index (AHI) and (A) NREC10, (B) NREC20, (C) NREC40, (D) NREC60, (E) NREC60, and (F) NREC100. r = Pearson correlation, NREC = respiratory events clusters normalized by sleep time. NRECx = respiratory events clusters defined by x-second threshold and normalized by sleep time.

**Table S4.** Fully adjusted Cox proportional hazard model for the NREC40 metric.

| variables | MACE |  | CV mortality |  |
| --- | --- | --- | --- | --- |
|  | Hazard ratio (CI) | proportionality test | Hazard ratio (CI) | proportionality test |
| Age |  |  |  |  |
| <50 | - | - | - | - |
| 50-70 | **2.27 (1.56, 3.31)** | 0.506 | **2.05 (0.64, 6.61)** | 0.782 |
| >70 | **6.82 (4.67, 9.97)** | 0.864 | **17.10 (5.39, 53.66)** | 0.659 |
| Gender | 0.68 (0.60, 0.76) | 0.129 | 0.78 (0.62, 0.98) | 0.932 |
| BMI | **1.01 (1.00, 1.02)** | 0.776 | 0.96 (0.94, 0.99) | 0.136 |
| TST | 0.97 (0.92, 1.03) | 0.631 | 0.94 (0.85, 1.04) | 0.562 |
| Race |  |  |  |  |
| White | - | - | - | - |
| Black | 0.94 (0.78, 1.14) | 0.068 | 0.96 (0.69, 1.34) | 0.553 |
| Other | 0.68 (0.46, 1.00) | 0.546 | - | - |
| Smoking |  |  |  |  |
| Never | - | - | - | - |
| Current | **1.60 (1.31, 1.95)** | 0.149 | 1.42 (0.91, 2.21) | 0.319 |
| Former | **1.17 (1.04, 1.32)** | 0.678 | 1.16 (0.92, 1.45) | 0.654 |
| Previous MI | **1.51 (1.27, 1.79)** | 0.375 | **2.24 (1.69, 2.96)** | 0.112 |
| Previous Stroke | **2.08 (1.67, 2.58)** | 0.866 | 1.35 (0.88, 2.06) | 0.389 |
| Previous CHF | **2.48 (1.97, 3.11)** | 0.232 | **2.76 (1.92, 3.95)** | 0.191 |
| Hypertension | **1.64 (1.40, 1.92)** | 0.833 | **2.16 (1.60, 2.92)** | 0.433 |
| COPD | **1.60 (1.10, 2.34)** | 0.289 | 0.48 (0.15, 1.50) | 0.543 |
| Diabetes mellitus | **1.78 (1.52, 2.08)** | 0.979 | **2.27 (1.74, 2.97)** | 0.844 |
| Beta blocker | 1.11 (0.95, 1.30) | 0.419 | 0.90 (0.67, 1.20) | 0.802 |
| Calcium blocker | **1.28 (1.10, 1.48)** | 0.982 | 0.98 (0.75, 1.30) | 0.708 |
| ACE inhibitors | 0.98 (0.84, 1.16) | 0.759 | 1.01 (0.76, 1.34) | 0.472 |
| Lipid lowering | 0.96 (0.82, 1.11) | 0.410 | 0.78 (0.58, 1.05) | 0.448 |
| NREC40 |  |  |  |  |
| Q1 | - | - | - | - |
| Q2 | **1.37 (1.15, 1.63)** | 0.445 | **1.82 (1.27, 2.60)** | 0.113 |
| Q3 | **1.26 (1.05, 1.49)** | 0.853 | **1.54 (1.08, 2.21)** | 0.501 |
| Q4 | **1.33 (1.12, 1.59)** | 0.713 | **1.51 (1.04, 2.19)** | 0.907 |

Bolded values indicate statistically significant (*p*<0.05). Parameter-specific proportionality test was conducted using Grambsch–Therneau tests. NREC = respiratory events clusters threshold normalized by sleep time, MACE = major adverse cardiovascular events, CV = cardiovascular, BMI = body mass index, TST = total sleep time, MI = myocardial infarction, CHF = congestive heart failure, COPD = chronic obstructive pulmonary disease, ACE = angiotensin-converting-enzyme. Q = quartile, CI = confidence interval.

**Table S5**. Patient characteristics in different NREC40 quartiles. Values are presented as medians (interquartile range) or counts (percentage) when appropriate.

| Characteristics | Q1 (n=1214) | Q2 (n=1214) | Q3 (n=1215) | Q4 (n=1214) |
| --- | --- | --- | --- | --- |
| CV mortality | 45 (3.7) | **96 (7.9)** | **101 (8.3)** | **106 (8.7)** |
| MACE | 216 (17.8) | **317 (26.1)** | **356 (29.3)** | **418 (34.4)** |
| Age | 60 (53-70) | **63 (55-72)** | **66 (58-74)** | **67 (59-74)** |
| Sex (male) | 872 (71.8) | **716 (59.0)** | **595 (49.0)** | **418 (34.4)** |
| BMI | 25.7 (23.4-28.5) | **27.3 (24.6-30.51)** | **28.3 (25.7-31.3)** | **29.4 (26.1-33.2)** |
| Race |  |  |  |  |
| White | 1023 (84.3) | **1067 (87.9)** | **1088 (89.5)** | **1088 (89.6)** |
| Black | 97 (8.0) | **69 (5.7)** | **68 (5.6)** | **76 (6.3)** |
| Other | 94 (7.7) | **78 (6.4)** | **59 (4.9)** | **50 (4.1)** |
| Smoking status |  |  |  |  |
| Never | 595 (49.0) | **592 (48.7)** | **542 (44.6)** | **519 (42.7)** |
| Current | 154 (12.7) | **112 (9.2)** | **98 (8.1)** | **93 (7.7)** |
| Former | 465 (38.3) | **510 (42.1)** | **575 (47.3)** | **602 (49.6)** |
| AHI | 4.3 (2.6-6.0) | **10.3 (8.1-12.8)** | **18.0 (14.4-22.4)** | **34.2 (25.5-45.7)** |
| TST (hour) | 6.4 (5.7-7.0) | **6.3 (5.6-6.9)** | **6.2 (5.5-6.8)** | **5.7 (5.0-6.5)** |
| Previous CVD |  |  |  |  |
| Prev stroke | 30 (2.5) | 30 (2.5) | 45 (3.7) | 42 (3.5) |
| Prev MI | 52 (4.3) | 77 (6.3) | 92 (7.6) | 112 (9.2) |
| Prev CHF | 20 (1.7) | 28 (2.3) | **37 (3.0)** | **51 (4.2)** |
| Comorbidities |  |  |  |  |
| Hypertension | 384 (31.6) | **465 (38.3)** | **533 (43.9)** | **598 (49.3)** |
| COPD | 25 (2.0) | **8 (0.7)** | **7 (1.0)** | 17 (1.4) |
| Diabetes mellitus | 54 (4.5) | **84 (6.9)** | **107 (8.8)** | **120 (9.9)** |
| Medications |  |  |  |  |
| Beta blockers | 106 (8.7) | **149 (12.3)** | 107 (8.8) | **184 (15.2)** |
| Calcium blocker | 124 (10.2) | 148 (12.2) | 152 (12.5) | **209 (17.2)** |
| ACE inhibitors | 117 (9.6) | 138 (11.4) | **154 (12.7)** | **180 (14.8)** |
| Lipid lowering | 105 (8.6) | **159 (13.1)** | **171 (14.1)** | **182 (15.0)** |
| NREC40 | 0.5 (0.1-0.7) | **1.6 (1.3-1.9)** | **3.1 (2.6-3.5)** | **5.8 (4.8-7.2)** |

Bolded values indicate statistical significance (*p*<0.05) with Mann-Whitney test for continuous variables and chi-squared test for categorical variables compared to Q1. Q = quartile, CV= cardiovascular, MACE = major adverse cardiovascular events, BMI = body mass index, AHI = apnea-hypopnea index, TST = total sleep time, CVD = cardiovascular disease, MI = myocardial infarction, CHF = congestive heart failure, COPD = chronic obstructive pulmonary disease, ACE = angiotensin-converting-enzyme. NRECx = respiratory events clusters defined by x-second threshold and normalized by sleep time.

**Table S6**. Model fits for the apnea–hypopnea index (AHI) and the number of respiratory event clusters (NREC) at each clustering threshold, for major adverse cardiovascular events (MACE) and cardiovascular mortality. Each row represents a Cox proportional hazards model containing the exposure as quartiles (lowest quartile as reference) together with the covariates.

| Models | MACE | | | CV mortality | | |
| --- | --- | --- | --- | --- | --- | --- |
|  | AIC | dAIC | P-value | AIC | dAIC | P_value |
| Covariates only | 20357.6 | - | - | 5103.4 | - | - |
| Covariates + AHI | 20360.9 | +3.3 | 0.438 | 5107.9 | +4.5 | 0.678 |
| Covariates + NREC10 | 20362.7 | +5.1 | 0.833 | 5097.3 | -6.1 | 0.006 |
| Covariates + NREC20 | 20359.8 | +2.3 | 0.292 | 5098.3 | -5.0 | 0.011 |
| Covariates + NREC40 | 20349.2 | -8.4 | 0.002 | 5098.0 | -5.4 | 0.009 |
| Covariates + NREC60 | 20354.0 | -3.6 | 0.022 | 5106.5 | +3.1 | 0.402 |
| Covariates + NREC80 | 20357.4 | -0.2 | 0.102 | 5106.3 | +2.9 | 0.371 |
| Covariates + NREC100 | 20355.7 | -1.9 | 0.048 | 5106.9 | +3.5 | 0.480 |

AIC = Akaike Information Criterion, dAIC = change compared to the AIC of covariates only model, AHI = apnea-hypopnea index, NRECx = respiratory events clusters defined by x-second threshold and normalized by sleep time. P-values calculated by likelihood ration test comparing each model with the covariate-only model.

**Table S7**. Cox proportional hazard modelling with considering NREC40 as a continuous variable with both linear and quadratic terms.

|  |  | MACE | CV mortality |
| --- | --- | --- | --- |
| Linear | NREC40 | **1.036 (1.012, 1.060)** | 1.012 (0.966, 1.059) |
| Quadratic | NREC40 | 0.984 (0.938, 1.032) | 1.020 (0.908, 1.145) |
|  | (NREC40) ^2 | **1.001 (1.001, 1.008)** | 0.999 (0.988, 1.010) |

Models adjusted for age, gender, body mass index, total sleep time, race, smoking status, along with history of myocardial infarction, stroke, congestive heart failure, systemic hypertension, chronic obstructive pulmonary disease, diabetes mellitus, beta blockers, calcium channel blockers, angiotensin-converting-enzyme inhibitors, and lipid lowering medications. MACE = major adverse cardiovascular events, CV = cardiovascular, NRECx = respiratory events clusters defined by x-second threshold and normalized by sleep time.

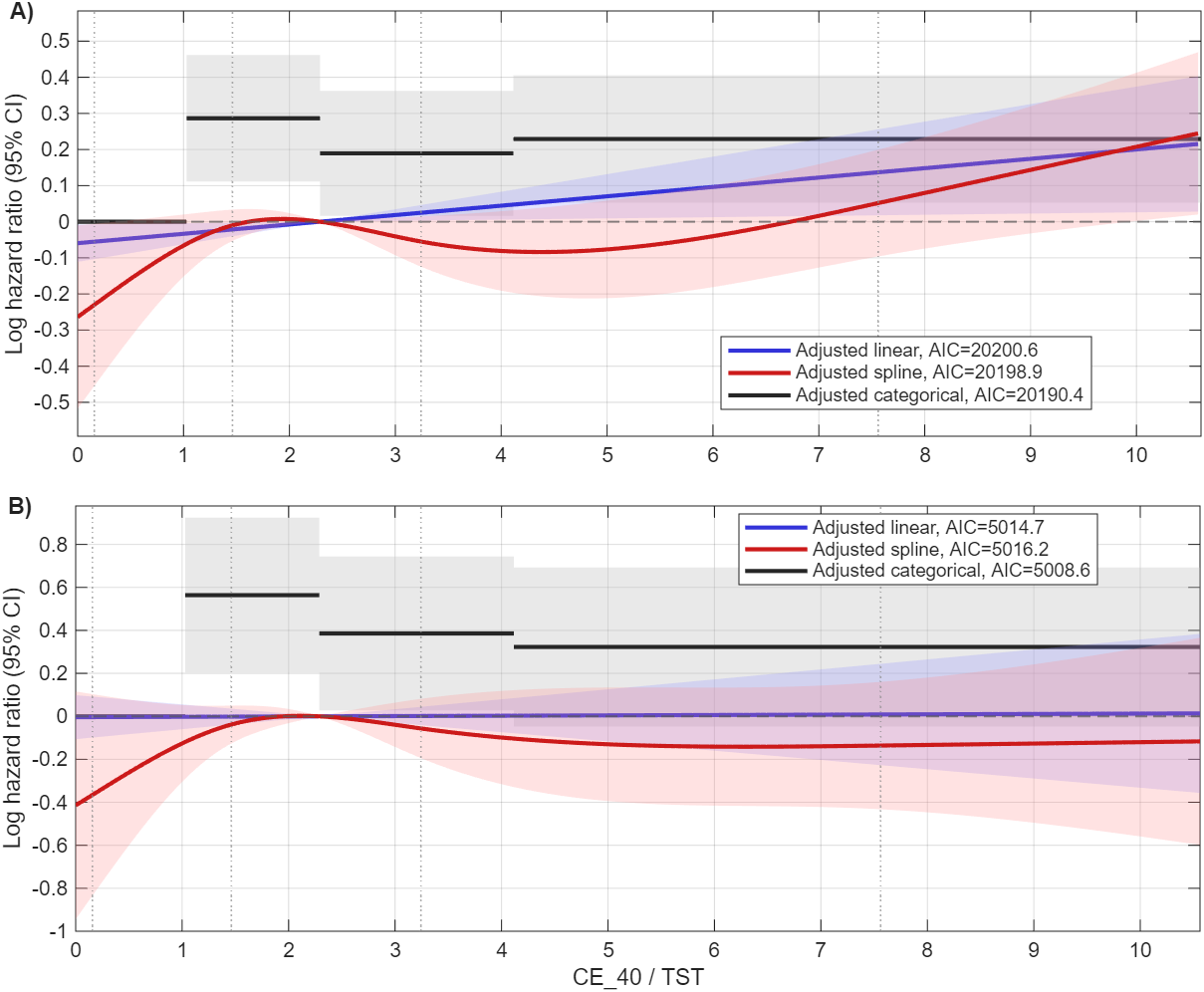

**Figure S7**. The exposure–response relationships of NREC40 with (A) MACE and (B) CV mortality. Models adjusted for age, gender, body mass index, total sleep time, race, smoking status, along with history of myocardial infarction, stroke, congestive heart failure, systemic hypertension, chronic obstructive pulmonary disease, diabetes, beta blockers, calcium channel blockers, angiotensin-converting-enzyme inhibitors, and lipid lowering medications. MACE = major adverse cardiovascular events, NREC = clustered events normalized by sleep time NRECx = respiratory events clusters defined by x-second threshold and normalized by sleep time, CV = cardiovascular, CI = confidence interval, AIC = Akaike information criterion.

**Table S8**. Competing risk modelling for considering the risk of non-CV mortality for MACE and CV mortality in NREC40 metric.

|  |  | MACE | *p* | CV mortality | *p* |
| --- | --- | --- | --- | --- | --- |
| NREC40 | Q1 | - |  | - |  |
|  | Q2 | **1.32 (1.10–1.58)** | 2.70e-03 | **1.84 (1.27–2.67)** | 1.32e-03 |
|  | Q3 | **1.26 (1.05–1.51)** | 1.14e-02 | **1.53 (1.04–2.23)** | 2.90e-02 |
|  | Q4 | **1.33 (1.11–1.60)** | 2.18e-03 | **1.49 (1.01–2.20)** | 4.52e-02 |

NRECx = respiratory events clusters defined by x-second threshold and normalized by sleep time, MACE = major adverse cardiovascular events, CV = cardiovascular, Q = quartile.
